# Anti-HIV-1 VRC07-523LS persists in human mucosal tissue for at least four months after intravenous administration (HVTN 128)

**DOI:** 10.64898/2026.12.02.26369518

**Authors:** Maria P. Lemos, Kelly E. Seaton, Jack Heptinstall, Ollivier Hyrien, Shiyu Chen, Kelvin Chiong, Angelina Sharak, Joshua A Weiner, Carmen A. Paez, Maija A. Anderson, Jane A Gwira, Laura L. Polakowski, Jennifer A. Johnson, Jon A. Gothing, Khady Diouf, Shelly Ramirez, Maurine D. Miner, Julie Czartoski, Margaret E. Ackerman, Janine Maenza, Lindsey R. Baden, Lucio Gama, M. Juliana McElrath, Georgia D. Tomaras, Stephen R. Walsh, the HVTN 128 study team

## Abstract

**Background:** Effective concentrations of broadly neutralizing monoclonal antibodies (mAbs) may help to protect mucosal tissues against HIV-1 sexual exposure.

**Methods:** Twenty-four healthy volunteers received 3 doses of VRC07-523LS (10mg/kg or 30mg/kg) intravenously (IV) every four months. Sera and mucosal VRC07-523LS levels were measured and normalized to IgG or protein to evaluate mAb mucosal concentrations, correlation to blood levels, and mAb penetration. Participants were randomized by sex to each dosing group; the study was open-label but testing laboratories were blinded to dose.

**Results:** VRC07-523LS was above baseline in sera of all participants at 2 and 16 weeks after each infusion (p≤0.008; n=24). At these timepoints, in rectal, cervical and vaginal biopsies, and semen and cervicovaginal secretions, VRC07-523LS was detectable in 80% of participants. VRC07-523LS penetration, as a percent of serum levels, was 14.8% for rectal biopsies, 12.4% for cervical biopsies, 12.6% for vaginal biopsies, 14.0% for cervicovaginal secretions, 1.68% for semen and 0.12% for rectal secretions. In rectal biopsies, VRC07-523LS levels were 1.44-fold higher (p<0.001) and penetration 1.5-fold higher (p=0.015) in females than males. At 2 weeks post-infusion, the 30mg/kg dose (n=13) led to levels that were 1.67-3.9 times higher in sera (p<0.001), rectal tissue (p<0.001) and cervicovaginal secretions (p=0.014) than the 10mg/kg dose (n=11). Serum VRC07-523LS correlated with levels in rectal biopsies (r=0.5-0.6 p<0.008) but rarely correlated with levels in the genital tract.

**Conclusion:** VRC07-523LS persists for at least 4 months in mucosal tissues, supporting the use of this mAb in HIV-1 prevention and treatment.

## Introduction

While many countries have made progress toward leveling HIV prevalence over the last few years, micro-epidemics with high rates of acquisition continue to occur in nearly all regions, even in countries possessing the full toolkit of proven prevention approaches (1). Furthermore, limitations of current preventive methods and interventions include side effects, cost, and individual compliance, highlighting the importance of the development of a safe, accessible, effective and durable biomedical option (2). One approach to prevention and/or treatment of infectious diseases is passive administration of monoclonal antibodies (mAbs), a modern refinement of a strategy that has been employed for more than 100 years against diverse disease targets and that is still used as pre-exposure prophylaxis (PrEP) and for postexposure prophylaxis (PEP) against rabies, measles, varicella zoster, SARS-CoV-2, respiratory syncytial virus, and other infectious diseases (3, 4).

Over the past two decades, there has been a concerted and successful effort to isolate broadly neutralizing antibodies from people living with HIV-1 (3–8). Subsequent research has provided considerable insight into the sites these antibodies target on HIV-1 and the functional mechanisms by which they neutralize the virus (9, 10). In the only efficacy trials of a mAb against HIV-1 conducted to date, the Antibody Mediated Prevention (AMP) trials, overall efficacy was not demonstrated, but protection was observed against HIV-1 strains with high sensitivity to the VRC01 mAb (IC80 < 1mcg/mL) (11). Current approaches to HIV-1 immunoprophylaxis aim to develop long-lasting mAbs with increased coverage for HIV-1 strains to increase protection (12).

VRC07 is a CD4-binding-site-targeting antibody created by the pairing of the light chain of VRC01 with a VRC01-family heavy chain identified by 454 pyrosequencing in the same donor as VRC01 (5). VRC07 was more potent than VRC01, with a longer complementarity-determining region 3 binding region; and was further engineered to increase its neutralization potency and breadth, including a G54H modification to the heavy chain, a E1/I2 deletion and a V3S modification to the light chain (5). Lastly, the mAb durability was improved through an LS modification to enhance recycling through the neonatal Fc receptor (FcRn) (13, 14). The resultant next-generation mAb, VRC07-523LS, is 5-to 8-fold more potent than VRC01 and VRC01LS and has considerably broader neutralization in vitro, with an IC50 < 1mcg/mL against 92% of HIV pseudoviruses (5, 13). In humans, VRC07-523LS administered alone had a serum half-life of 42-48 days, with the highest peaks and troughs seen after intravenous (IV) administration (15, 16). To further evaluate the potency and breath against circulating HIV-1, multiple studies have now assessed the safety and tolerability of VRC07-523LS given in combination with other anti-HIV-1 antibodies that recognize complementary regions of Env (17–22).

One gap in the field is defining VRC07-523LS biodistribution into sites of viral sexual transmission in humans. Since the majority of HIV acquisitions worldwide are the result of sexual exposure (1, 23), it is important to assess the mAb concentrations at the vagina/cervix, rectum/distal colon, and/or penis, as they represent the initial areas of infection and early replication (24–29). Additionally, serum pharmacokinetics (PK) might not represent the mAb concentrations at these mucosal sites (14, 30, 31).

In HVTN 104, a phase 1 study that preceded the AMP studies (32, 33), an ancillary study was conducted to obtain mucosal tissue samples from participants who received VRC01. VRC01 was detected within two weeks post-infusion in sera, rectal secretions and biopsies from men, and in cervicovaginal secretions and vaginal biopsies from women. At this timepoint, in vaginal and rectal tissue explants from infused participants, VRC01 was functional and capable of protecting from Bal26 HIV-1 ex vivo challenges (neutralization IC80 = 0.17mcg/mL) (32). Recently, VRC01LS was also shown to reach the rectal compartments in men and the cervicovaginal compartments of women (23), and to provide protection in ex vivo challenges for an extended 24 week period (34). Whether VRC07-523LS achieves similar localization and enhanced durability in mucosal tissues is unknown, as the penetration of antibodies into tissues is determined by charge and osmotic pressures, the size of the paracellular pores of each organ, and the amount of transport mediated by FcRn (35–40).

We therefore designed a randomized clinical trial delivering three administrations of VRC07-523LS at two different doses to examine mAb levels in both mucosal secretions and tissues of healthy males and females without HIV-1. VRC07-523LS levels were examined in each compartment compared to baseline pre-infusion levels, and in males and females compared to each other, among anatomical compartments and across timepoints post-infusion. Because of repeated mucosal sampling and associated safety precautions to prevent infection, participants with low likelihood of HIV acquisition were recruited into this phase 1 study to advance our understanding of safety and tolerability of the mAb after repeated doses, and its penetration into mucosal compartments.

## Results

### Study Conduct

The HVTN 128 study enrolled 28 healthy adults without HIV 18 through 50 years of age from Seattle and Boston, to receive a total of three IV infusions of VRC07-523LS, one every 4 months (**Figure 1A**). Enrollments were conducted between 29 January 2019 and 17 September 2019. Eleven participants (5 males and 6 females) received 10mg/kg IV infusions of VRC07-523LS (**Figure 1A**, blue headings); thirteen participants (7 males and 6 females) received 30mg/kg IV infusions of VRC07-523LS (**Figure 1A**, red headings). Four enrolled participants provided baseline samples but withdrew from the study prior to receiving study product and were replaced by new enrollees. After infusions, one participant was terminated before receiving the 2^nd^ infusion (**Figure 1A**, dark gray squares) and two discontinued study product before completing all infusions, but all three continued to be followed for safety (**Figure 1A**, light gray squares). Overall, 87.5% of participants who received an infusion remained in the study until the last study visit, yielding a median follow-up time of 48 weeks for each study arm.

**Figure 1.**
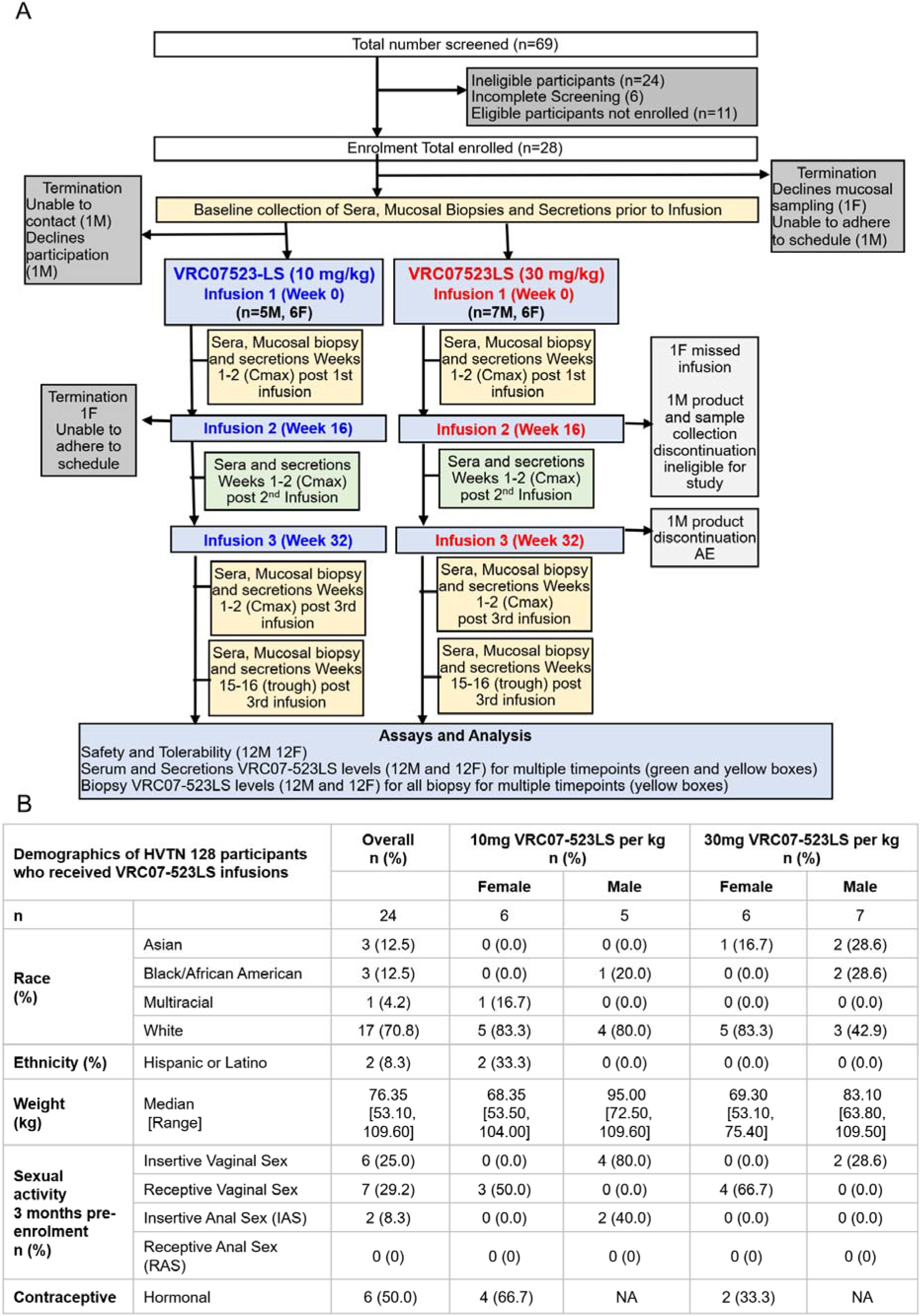
Study conduct and participant demographics. (A) CONSORT diagram depicting participants enrolled to receive VRC07-523LS 10mg/kg ×3 (blue) or 30mg/kg ×3 (red). Mucosal biopsies (rectal, cervical, vaginal), secretions and sera were collected at baseline and after the 1^st^ and 3^rd^ infusions (yellow boxes). Collections of semen, cervicovaginal and rectal secretions and sera (green boxes) were also conducted after the 2^nd^ IV infusion. In gray boxes are those not enrolled or terminated (dark) or those missing infusions or discontinuing product (light). Females (F), Males (M); n indicates the number of participants. (B) Demographics, weight and sexual behaviors and contraceptive use of the participants receiving VRC07-523LS. Except for weight, the number of participants (n) is detailed in every box, followed by the percent of total in each column. For weight, median and range are depicted.

Of the 24 participants who received infusions, 12 (50%) were males, 22 (91.7%) identified as non-Hispanic and 18 (75.5%) were white (**Figure 1B).** The median age was 27 (range 18-45). Most males were engaged in insertive sex in the past 3 months (vaginal (n=6; 50%) or anal (n=2; 16.6%)) and females practiced receptive vaginal sex (n=7; 58.6%) in the past 3 months. No participant reported receptive anal sex in the past 3 months. Among females, 50% used hormonal contraceptives (oral or progestin intrauterine devices [IUDs]); 50% used non-hormonal methods such as condoms or non-hormonal IUDs, etc. Demographics were comparable among infusion groups. However, because 1) VRC07-523LS was dosed by body weight, and 2) there were differences in body weight among males and females (10mg/kg p=0.126; 30mg/kg p=0.012; **Figure 1B**), VRC07-523LS levels were normalized by body weight or total dose to account for the differential dosage across sexes.

Blood and mucosal secretions were collected at baseline (enrollment visit), 2 weeks and 16 weeks after each infusion (**Figure 1A**, yellow and green boxes). Mucosal biopsies were collected only at baseline (enrollment visit; pre-infusion), 2 weeks and 16 weeks after the 3^rd^ infusion (**Figure 1A**, yellow boxes). Male participants provided sera, semen, rectal secretions, and rectal biopsies. Females provided sera, cervicovaginal and rectal secretions, as well as cervical, vaginal and rectal biopsies. Together, these samples allowed us to monitor VRC07-523LS levels in blood and multiple mucosal compartments relevant to sexual transmission of HIV.

### Safety and tolerability of VRC07-523LS Infusions

Local and systemic solicited adverse events were monitored after each mAb infusion. For local signs and symptoms, nine of 24 participants who received infusions reported mild pain or tenderness at the infusion site (37.5%); six in the 30mg/kg arm (54.5%) and three in the 10mg/kg arm (23.1%; **Figure 2A**). Three participants had mild erythema or induration (grade 1: 1.25-5cm diameter; 12.5%). For systemic solicited signs and symptoms after any of the infusions, 12 participants reported mild symptoms (50%), seven reported moderate (29.2%) and two reported severe symptoms, including arthralgia, myalgia, chills and malaise (**Figure 2B**).

**Figure 2.**
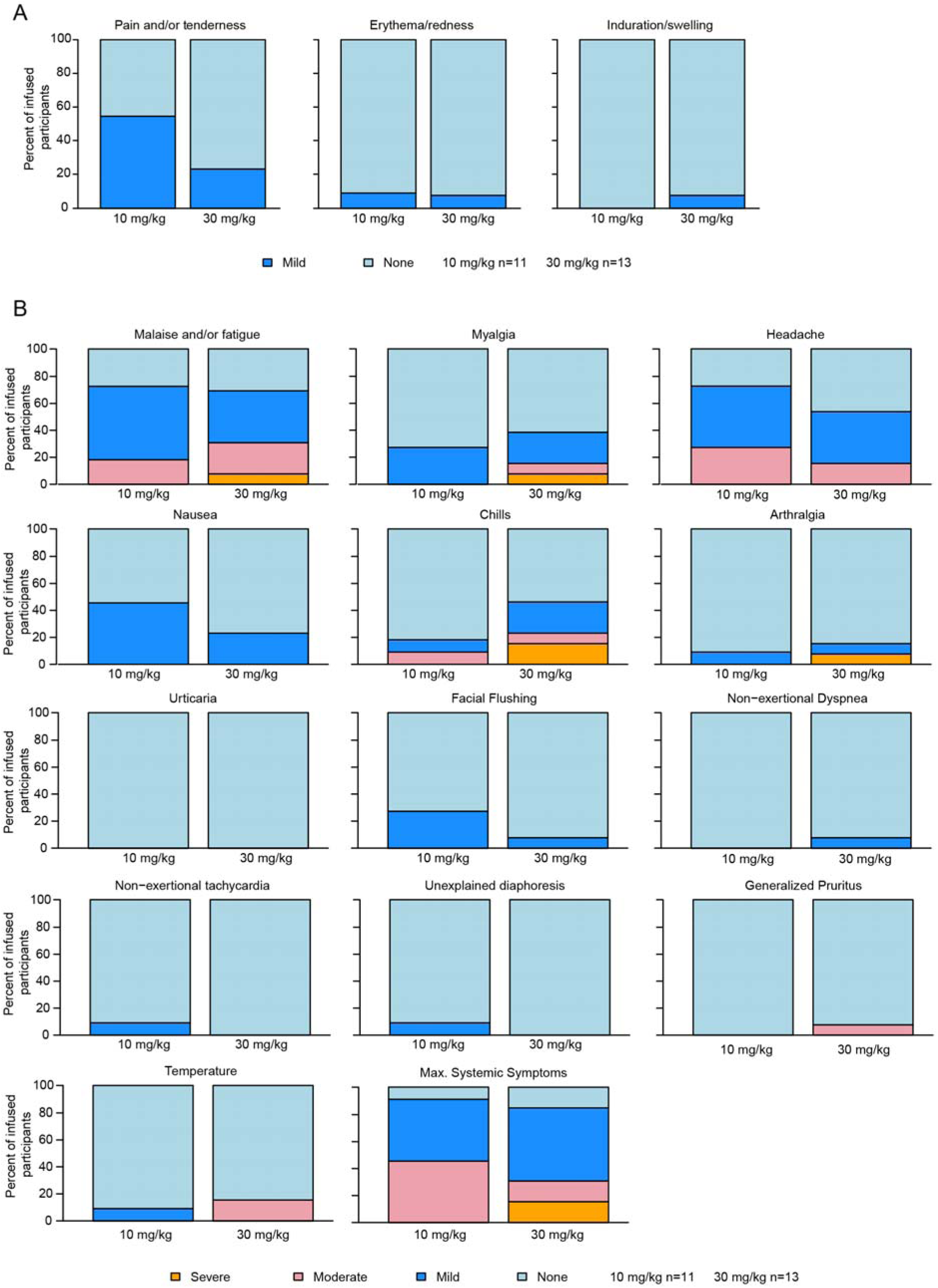
Solicited AEs after VRC07-523LS infusions. (A) Local signs and symptoms and (B) systemic signs and symptoms in participants receiving 10mg/kg (n=11) and 30mg/kg (n=13) VRC07-523LS. Graphs depict the percent of participants infused in each study arm with a given solicited AE after each of the infusions. Assessments were conducted 0-3 days after each infusion. All 24 participants who received infusions are included. The severity of the events was graded as none (light blue), mild (dark blue), moderate (pink), and severe (orange).

In addition, 14 unsolicited adverse events (AEs) reported by ten participants were deemed related to the study product (three in 10mg/kg and seven in 30mg/kg; **Table S1**). Seven participants (two in 10mg/kg and five in 30mg/kg) reported Infusion Related Reactions (IRRs); defined as a constellation of signs and symptoms that impact multiple systems, deemed by the clinical investigators to be related and have a temporal relationship to study product administration. In one of these IRR cases (128-31), study product was permanently discontinued due to the IRR clinical presentation with severe chills. In another participant (128-25), infusions were permanently discontinued as the participant was deemed ineligible due to pre-existing asthma.

A total of four mAb reactions were reported in four participants split evenly among study arms (**Table S1**). The term “mAb reaction” was used to describe related signs and symptoms attributed to the mAb or any excipient in the mAb infusion, regardless of the allergic or non-allergic mechanism. Among these, there was one moderate related unsolicited AE, generalized pruritus, reported in a 30mg/kg recipient after receiving the full dose, that resolved without treatment and did not recur with subsequent infusions (128-35). Participant 128-37 had mild oral pruritus, participant 128-21 had mild facial flushing; both had no events with subsequent infusions (**Table S1)**. Participant 128-24 reported mild chills after the 3^rd^ (last) infusion. In both infusion groups, safety clinical laboratory assays (including blood cell counts, serum creatinine, alanine aminotransferase, urinalyses) did not demonstrate any clinically significant abnormalities after infusions.

### Anti-drug antibody (ADA)

We examined the presence of ADA in the participants. To assess the development of antibodies in response to VRC07-523LS infusions, we examined ADA activity in the sera collected 16 weeks after the second and third infusions. No participant had any positive ADA responses at either of these time points. This strongly suggests that VRC07-523LS infusions did not trigger the development of ADA.

At baseline, four of the 24 participants had ADA detected in their sera that cannot be attributed to the mAb infusions. They tested negative for ADA after the 2^nd^ and 3^rd^ infusions, suggesting no increase from the baseline measurement. All four baseline ADA+ individuals (128-22, 128-24, 128-25 and 128-37) reported related IRRs or mAb reactions after the first infusion, with different signs and symptoms (**Table S1**); two baseline ADA-positive participants (128-22 and 128-37) reported mild local solicited AEs (pain and/or tenderness at the infusion site). Nevertheless, four ADA-negative participants (128-18, 128-27, 128-21, 128-35) also reported IRRs and mAb reactions after the first infusion.

### Acceptability of trial participation

All enrolled participants provided serum and mucosal samples at baseline (n=28). Of the 24 who received infusions, sixteen participants (nine males and seven females) provided mucosal samples at all seven pre-specified time points. Of the 28 participants who provided mucosal samples prior to infusion, one participant reported social impacts due to trial participation, affecting a relationship. At each visit, one participant (3.5% of responses) reported the mucosal collections were “a little unacceptable” or “neutral”; all others reported them as acceptable (either “a lot,” “somewhat,” or “a little”). Together, this acceptability suggested most participants tolerated repeated mucosal sampling well.

### Quantitation of VRC07-523LS in serum, rectal tissue and rectal secretions

We examined VRC07-523LS levels in sera, rectal tissue and secretions from female and male participants using quantitative assays based on binding to the anti-idiotype 5C9 antibody. VRC07-523LS was evaluated using a validated Pharmacokinetics Binding Antibody Multiplex Assay (PK-BAMA) (15, 41) at baseline, 2 weeks and 16 weeks after each of three antibody infusions (**Figure 3A and 3B**). Measurements were normalized by weight and total IgG in the sample to permit comparisons across time in all study participants. As expected, in both males and females, 2-week post-infusion sera had the highest level of VRC07-523LS of the timepoints measured (**Figures 3A, 3B** and **Table S2,** Maximal concentration (Cmax)). For example, 10mg/Kg Cmax in serum post 1^st^ infusion was 0.13 pg mAb/ ng of IgG per Kg of body weight (IQR 0.12-0.15) for females and 0.087 pg mAb/ ng of IgG per Kg of body weight (IQR 0.076-0.096) for males; whereas the 30mg/Kg Cmax in serum for females was 0.27 pg of mAb/ ng of IgG per Kg of body weight (IQR 0.25-0.3) and for males was 0.22 pg of mAb/ ng of IgG per Kg of body weight (IQR 0.2-0.28). At 16 weeks post-infusion, median serum VRC07-523LS levels had decayed to 15-23% of the Cmax and were detectable above baseline in all participants (comparisons to baseline in females p=0.003 (**Figure 3A)** and males p=0.004 receiving infusions (**Figure 3B** and **Table S2)**). For instance, at 16 weeks post 3^rd^ infusion, females receiving 10mg/Kg had decayed from Cmax to 0.026 pg of mAb/ ng of IgG per Kg of body weight (IQR 0.022-0.033); males receiving 10mg/Kg had 0.021 pg of mAb/ ng of IgG per Kg of body weight (IQR 0.019-0.025).

**Figure 3.**
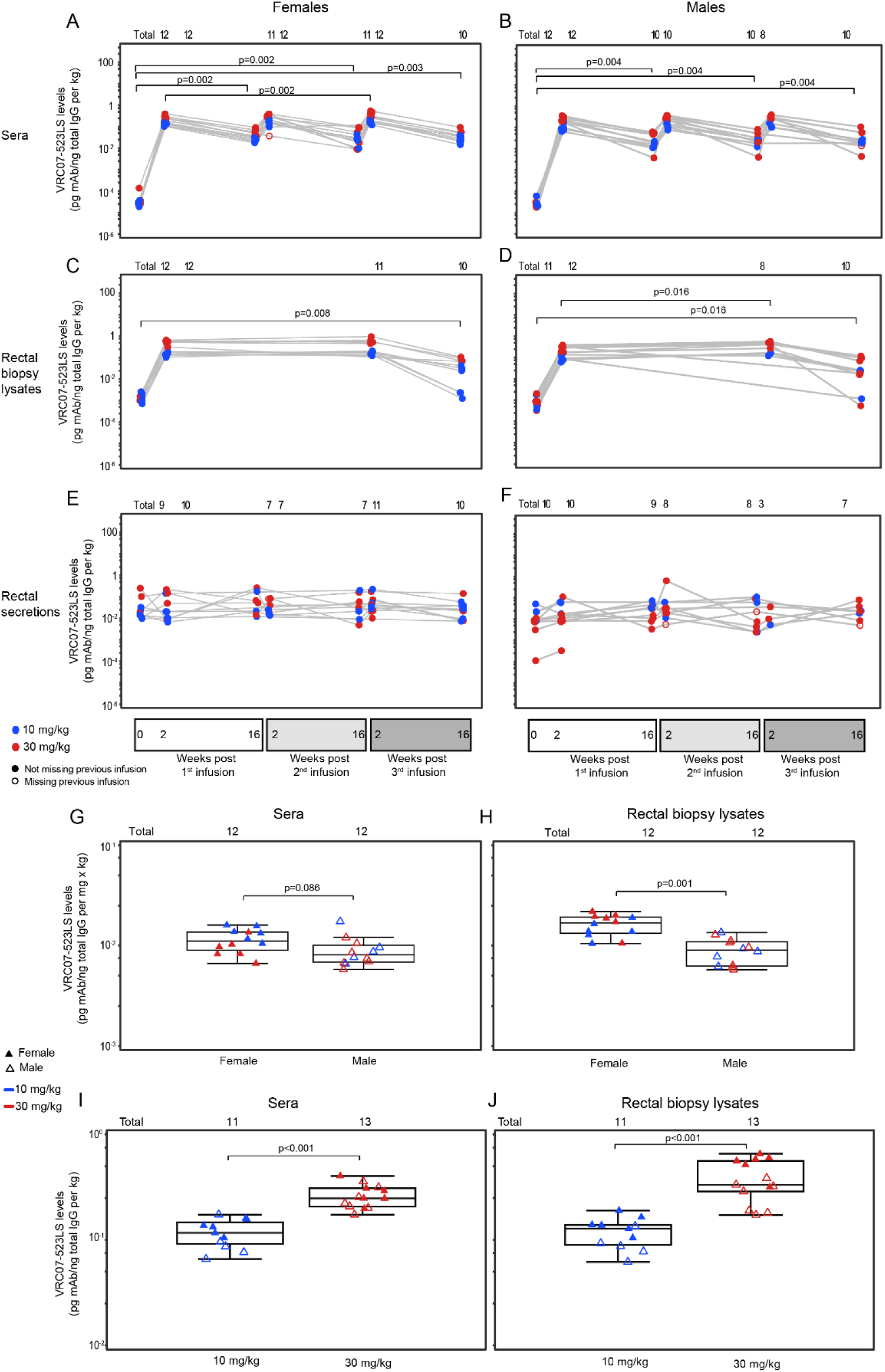
VRC07-523LS is detectable in sera and rectal tissue, but not in rectal secretions. VRC07-523LS levels in participants receiving 10mg/kg ×3 (blue) or 30mg/kg ×3 (red) were measured in sera (A-B), rectal biopsy lysates (C-D), and rectal secretions (E-F) from females (A,C,E) and males (B,D,F). VRC07-523LS concentrations were normalized to total IgG in each compartment (using reference values for sera or BioPlex measurements for mucosal samples); these values were divided by body weight. Timepoints on the X axis depict target time after each of the infusions; it represents the end of the visit window, which is usually an interval of 1-2 weeks, except for 16 weeks post 2^nd^ infusion visit (which was 15-33 weeks to accommodate COVID pandemic restrictions). Benjamini-Hochberg (BH) adjusted Wilcoxon signed-rank tests were used to compare baseline to infusion timepoints, and 2 weeks post 1^st^ infusion to 2 weeks post 3^rd^ infusion. Empty circles represent data collected after a missed infusion. Numbers at the top of each graph and each timepoint represent the number of participants contributing data to each timepoint. (G-H) VRC07-523LS levels were compared across sexes in sera (G) and rectal biopsy lysates (H) using Wilcoxon rank-sum tests. VRC07-523LS concentrations in (G-H) were normalized to total IgG in each compartment (using reference values for sera or BioPlex measurements for mucosal samples) and those values were divided by the amount of antibody administered, to adjust for dose and weight differences. Females (filled triangles) and males (open triangles) were examined 2 weeks after the 1^st^ infusion receiving VRC07-523LS 10mg/kg (blue) or 30mg/kg (red). Box plots have a thick line defining the median, boxes defining the 25% IQR and 75% IQR and whiskers for the range. Numbers at the top of each box represent the number of participants contributing data to the aggregate measures. (I-J) Comparisons VRC07-523LS levels in sera (I) and rectal biopsy lysates (J) among the 10mg/kg and 30mg/kg dose groups. VRC07-523LS concentrations from 2 weeks post 1^st^ infusion were normalized to total IgG in each compartment and body weight. VRC07-523LS units are pg of mAb/ng of total IgG per kg of weight. BH-adjusted Wilcoxon signed-rank tests were used to examine the levels across doses.

VRC07-523LS in mucosal samples was evaluated using Single Molecule Counting Technology (SMCxPro) for increased sensitivity. Lysates from rectal biopsies also demonstrated the highest VRC07-523LS levels at 2 weeks post-infusion (**Figure 3C, 3D and Table S2**). Namely, in rectal biopsies 10mg/Kg Cmax post 1^st^ infusion was 0.14 pg mAb/ ng of IgG per Kg of body weight (IQR 0.13-0.16) for females and 0.087 pg mAb/ ng of IgG per Kg of body weight (IQR 0.078-0.093) for males; whereas the 30mg/Kg Cmax for females was 0.57 pg of mAb/ ng of IgG per Kg of body weight (IQR 0.53-0.6) and for males was 0.29 pg of mAb/ ng of IgG per Kg of body weight (IQR 0.19-0.33). Median rectal VRC07-523LS levels at 16 weeks post-3^rd^ infusion decayed to 8-15% of Cmax, but mAb was detectable above baseline in nine out of ten (90%) 10mg/kg recipients and eight out of nine (89%) 30mg/kg recipients, indicating distribution and durability in the rectal mucosa (comparisons to baseline in females p=0.008 (**Figure 3C**) and males p=0.016 (**Figure 3D** and **Table S2**)). For example, females receiving 10mg/Kg at 16 week post-infusion had 0.013 pg of mAb/ ng of IgG per Kg of body weight (IQR 0.0024-0.03); whereas males receiving 10mg/Kg had 0.023 pg of mAb/ ng of IgG per Kg of body weight at 16 weeks post-infusion (IQR 0.017-0.024). In contrast, VRC07-523LS was not detected above baseline levels at any post-infusion timepoints in rectal secretions in either males or females (**Figure 3E**, **3F and Table S2**) suggesting that minimal VRC07-523LS accumulates in the rectal lumen.

To assess accumulation from the previous infusion, we compared the VRC07-523LS levels after the 1^st^ and 3^rd^ infusions (**Figure 3A, 3B, 3C, 3D and Table S2**). In serum from females, we saw a 38% increase in the level of VRC07-523LS (p=0.002) after the 3^rd^ infusion compared to the 1^st^ (**Figure 3A and Table S2**). For instance, females receiving 30mg/Kg had a mean VRC07-523LS 0.36 pg of mAb/ ng of IgG per Kg of body weight (IQR 0.3-0.46) at 2 weeks post 3^rd^ infusion, and a mean VRC07-523LS level of 0.27 pg of mAb/ ng of IgG per Kg of body weight (IQR 0.25-0.3) at Cmax after the first infusion. In the serum from males, we observed a 19.2% increase in VRC07-523LS levels (p=0.059) at 2 weeks after the 3^rd^ infusion compared to the 1^st^ infusion (**Figure 3B and Table S2**). For example, 2 weeks post 3^rd^ infusion, male participants receiving 30mg/Kg had a mean VRC07-523LS level of 0.3 pg of mAb/ ng of IgG per Kg of body weight (IQR 0.28-0.33) at 2 weeks post 3^rd^ infusion, compared to 0.22 pg of mAb/ ng of IgG per Kg of body weight (IQR 0.2-0.28) at 2 weeks post 1^st^ infusion.

In rectal tissue, females did not show evidence of VRC07-523LS accumulation (p=0.278; **Figure 3C; Table S2**), whereas males demonstrated a 57% increase between the 1^st^ and 3^rd^ infusions (p=0.016; **Figure 3D**). Namely, 30mg/Kg infusions in male rectal lysates led to 0.43 pg of mAb/ ng of IgG per Kg of body weight (IQR 0.42-0.5) at 2 weeks post 3^rd^ infusion, whereas 0.29 pg of mAb/ ng of IgG per Kg of body weight (IQR 0.19-0.33) were detected two weeks after the 1^st^ infusion. Additional linear mixed effects analysis of the impact of time since infusion suggested the comparison between 1^st^ and 3^rd^ infusion was confounded by small differences in the day of collection following the infusion, and the COVID restrictions delays between 2^nd^ and 3^rd^ infusions. Thus, differences could be due to accumulation or due to the effect of earlier sampling after 3^rd^ infusion (median 7 days) versus after the 1^st^ infusion (median 10.5 days), even though all sampling was done within the protocol-specified windows.

We also examined differences in VRC07-523LS levels across sexes in sera and rectal tissues at the early timepoints, when all participants had provided samples (**Figure 3G, 3H and Table S2**). At 2 and 16 weeks post-1^st^ infusion, VRC07-523LS levels in females trended higher in serum than those of males **(Figure 3G**; Cmax p=0.086; 16 weeks post-1^st^ infusion p=0.074) even after normalization to total IgG and total mAb administered (mg × kg). At Cmax, median VRC07-523LS levels in rectal tissues of females were 1.44 times higher than those in males (**Figure 3H**; p=0.001). At Cmax, female rectal biopsies had a median VRC07-523 LS of 0.017 pg of mAb/ng of IgG per total mAb dose (mg × Kg) (IQR 0.014-0.019) vs males who had a median of 0.009 pg of mAb/ ng of IgG per total mAb dose (mg × Kg) (IQR 0.0063-0.011).

Additionally, we studied the differences in VRC07-523LS levels between the two dosing groups, by comparing IgG and weight-normalized VRC07-523LS levels. Consistent with the dose infused, participants receiving 30mg/kg had 1.67-2.45 times more VRC07-523LS in serum than the 10mg/kg recipients (p<0.001; **Figure 3I**). The 10mg/Kg recipients had a serum median of 0.12 pg of mAb/ ng of IgG per Kg of body weight at Cmax (IQR 0.091-0.15), whereas 30mg/Kg recipients had 0.25 pg of mAb/ ng of IgG per Kg of body weight (IQR 0.21-0.31). Likewise, in rectal tissue, participants receiving 30mg/kg dosing had 2.61-3.04 times more VRC07-523LS than the 10mg/kg recipients (p<0.001; **Figure 3J**). The 10mg/Kg recipients had a rectal biopsy median of 0.13 pg of mAb/ ng of IgG per Kg of body weight at Cmax (IQR 0.09-0.14), whereas 30mg/Kg recipients had 0.33 pg of mAb/ ng of IgG per Kg of body weight (IQR 0.29-0.56). These results suggest that at the population level, differences in infusion dose translated into proportional changes in sera and rectal biopsy VRC07-523LS levels.

### VRC07-523LS levels in the genital tract

We also evaluated VRC07-523LS levels in cervical biopsies, vaginal biopsies, cervicovaginal secretions and seminal fluid, to examine VRC07-523LS biodistribution into the female and male genital tracts, normalizing by IgG and body weight. In lysates from cervical and vaginal biopsies, the highest VRC07-523LS levels were at the 2 weeks post infusion. For instance, at 2 weeks post 1^st^ infusion, cervical biopsies from female participants receiving 10mg/Kg VRC07-523LS had 0.062 pg of mAb/ ng of IgG per Kg of body weight (IQR 0.039-0.078), and those receiving 30mg/kg infusions had 0.13 pg of mAb/ ng of IgG per Kg of body weight (IQR 0.12-0.15; **Figure 4A** and **Table S2**). Similarly, vaginal biopsies from female participants receiving 10mg/Kg VRC07-523LS had 0.077 pg of mAb/ ng of IgG per Kg of body weight (IQR 0.07-0.079), and those receiving 30mg/kg infusions had 0.19 pg of mAb/ ng of IgG per Kg of body weight (IQR 0.15-0.22; **Figure 4B** and **Table S2**).

**Figure 4.**
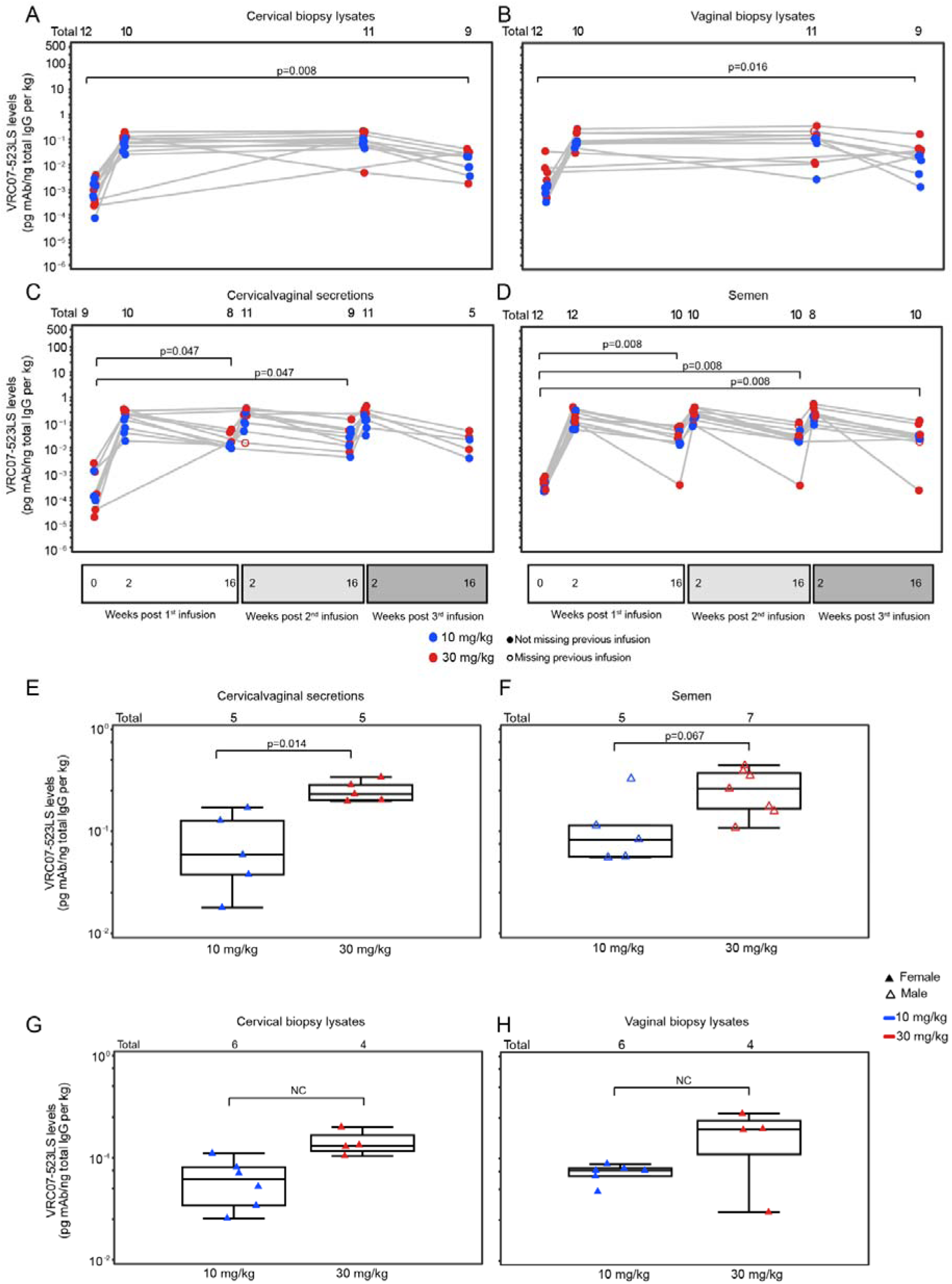
VRC07-523LS is detectable in vaginal and cervical biopsies, semen and cervicovaginal secretions. VRC07-523LS levels in participants receiving 10mg/kg ×3 (blue) or 30mg/kg ×3 (red) was measured in cervical (A) and vaginal (B) biopsy lysates, cervicovaginal secretions (C) and semen (D). VRC07-523LS concentrations were normalized to body weight and total IgG in each compartment (using reference values for sera or Bioplex measurements for mucosal samples). Females provided cervicovaginal samples (A,B,C); males provided semen (D). Timepoints in the X axis depict target time after each of the infusions; it represents the end of the visit window, which is usually an interval of 1-2 weeks, except for 16 weeks post 2^nd^ infusion visit (which was 15-33 weeks to accommodate COVID pandemic restrictions). X axis depicts. Wilcoxon signed-rank tests were used to compare baseline to infusion timepoints. Empty circles represent collections after a missed infusion. Numbers at the top of each box represent the number of participants contributing data to the aggregate measures. (E-H) Comparisons VRC07-523LS levels in cervicovaginal secretions (E), semen (F), cervical biopsy lysates (G), and vaginal biopsy lysates (H) among the 10mg/kg and 30mg/kg dose groups. BH-adjusted Wilcoxon signed-rank tests were used to examine the levels across doses. NC refers to not calculated comparisons due to n<5 per group.

Median cervical VRC07-523LS levels at 16 weeks post-3^rd^ infusion decayed to 12-21% of Cmax, with the median mAb levels still above baseline (p=0.008) in both dosing groups (**Figure 4A and Table S2**). For example, at 16 weeks post 3^rd^ infusion, the 10mg/Kg dose had 0.0081 pg of mAb/ ng of IgG per Kg of body weight (IQR 0.0077-0.021) and the 30mg/Kg dose had had 0.03 pg of mAb/ ng of IgG per Kg of body weight (IQR 0.021-0.034). Likewise, median vaginal VRC07-523LS levels at 16 weeks post-3^rd^ infusion decayed to 14-47% of Cmax; and the median mAb levels were still detectable above baseline (p=0.016) in 4/5 (80%) 10mg/kg recipients and 4/4 (100%) 30mg/kg recipients (**Figure 4B** and **Table S2**). Namely, at 16 weeks post 3^rd^ infusion, the 10mg/Kg dose had 0.015 pg of mAb/ ng of IgG per Kg of body weight (IQR 0.0043-0.023) and the 30mg/Kg dose had had 0.043 pg of mAb/ ng of IgG per Kg of body weight (IQR 0.038-0.077). There was no evidence of accumulation in the cervical and vaginal biopsies when comparing 2 weeks post-infusion time points after 1^st^ and 3^rd^ infusions (**Figure 4A, 4B and Table 2**).Together these results support VRC07-523LS tissue distribution and durability in the female genital tract (FGT) tissue.

In contrast to the rectal secretions (**Figure 3E** and **3F**), VRC07-523LS was detected in cervicovaginal secretions at all post-infusion time points (**Figure 4C, Table S2**). In cervicovaginal secretions, VRC07-523LS levels peaked at 2 weeks post-infusion; for example, the cervicovaginal levels at 2 weeks per 1^st^ infusion for 10mg/Kg recipients were 0.059 pg of mAb/ ng of IgG per Kg of body weight (IQR 0.038-0.13) and for the 30mg/Kg dose was 0.23 pg of mAb/ ng of IgG per Kg of body weight (IQR 0.2-0.28; **Figure 4C, Table S2**). Cervicovaginal secretion VRC07-523LS levels decayed to 18-31% of Cmax by 16 weeks post-1^st^ infusion (p=0.047) and 2^nd^ infusion (p=0.047). Several cervicovaginal secretion samples collected after the 3^rd^ infusion failed quality control and were therefore excluded, consequently underpowering the comparisons between baseline and the 3^rd^ infusion (p=0.242).

Similar to cervicovaginal secretions, VRC07-523LS was highest in semen from most male participants at 2 weeks after each infusion. (**Figure 4D; Table S2**). For instance, the Cmax for 10mg/Kg recipients was 0.083 pg of mAb/ ng of IgG per Kg of body weight (IQR 0.056-0.11) and the Cmax for the 30mg/Kg dose was 0.26 pg of mAb/ ng of IgG per Kg of body weight (IQR 0.17-0.37; **Figure 4D, Table S2**). VRC07-523LS was still detectable in semen at 16 weeks post-infusion (comparison to baseline p=0.008), except for one participant receiving 30mg/kg infusions. At 16 weeks post 3^rd^ infusion, semen levels had decayed to 0.027 pg of mAb/ ng of IgG per Kg of body weight (IQR 0.024-0.031) for the 10mg/Kg dose, and to 0.029 pg of mAb/ ng of IgG per Kg of body weight (IQR 0.019-0.078) for the 30mg/Kg dose. These findings suggest better penetration of VRC07-523LS into the lumen of the female and male genital tracts than the rectal lumen.

We also compared the blood and mucosal mAb levels between VRC07-523LS dose groups 2 weeks post-infusion. In cervicovaginal secretions, 30mg/kg recipients had 2.1-3.9-fold more antibody than 10mg/kg recipients (p=0.014; **Figure 4E; Table S2**). In semen, 30mg/kg recipients had 1.8-3.2-fold more antibody than 10mg/kg recipients (p=0.067; **Figure 4F; Table S2**). Statistical comparisons between doses within cervical and vaginal tissues could not be made due to the 30mg/kg groups having fewer than five participants; however the 2.0-2.5-fold increase was similar for these samples **(Figure 4G, 4H)**. Thus, these results suggest that at the population level, the dose effects were also proportional in the genital tract.

### Correlations between mucosal compartments and serum levels

Next, we examined the correlations between VRC07-523LS levels in sera and the VRC07-523LS levels in tissues obtained in each participant at 2 weeks post-1^st^ infusion, 2 weeks post-3^rd^ infusion and 16 weeks post-3^rd^ infusion (**Figure 5**). We used the mAb amount administered (mg × Kg) and IgG-normalized levels for the comparisons, to include participants receiving both the 30mg/kg and the 10mg/kg doses. No correlation was observed among cervical biopsy lysates and sera at any of the time points tested (**Figure 5 left panels**). Vaginal biopsy lysates had a trend of a correlation with sera at 2 weeks post-1^st^ infusion (r=0.53 p=0.087) and vaginal samples were significantly correlated with sera at 2 weeks post 3^rd^ infusion (r=0.51 p=0.058; **Figure 5 center panel**). Rectal biopsy lysates significantly correlated well at 2 weeks post-first infusion (r=0.6 p=0.032) and trended to correlate at the other time points (2 weeks post 3^rd^ infusion r=0.51 p=0.058; 16 weeks post 3^rd^ infusion r=0.6 p=0.065; **Figure 5 right panels**).

**Figure 5.**
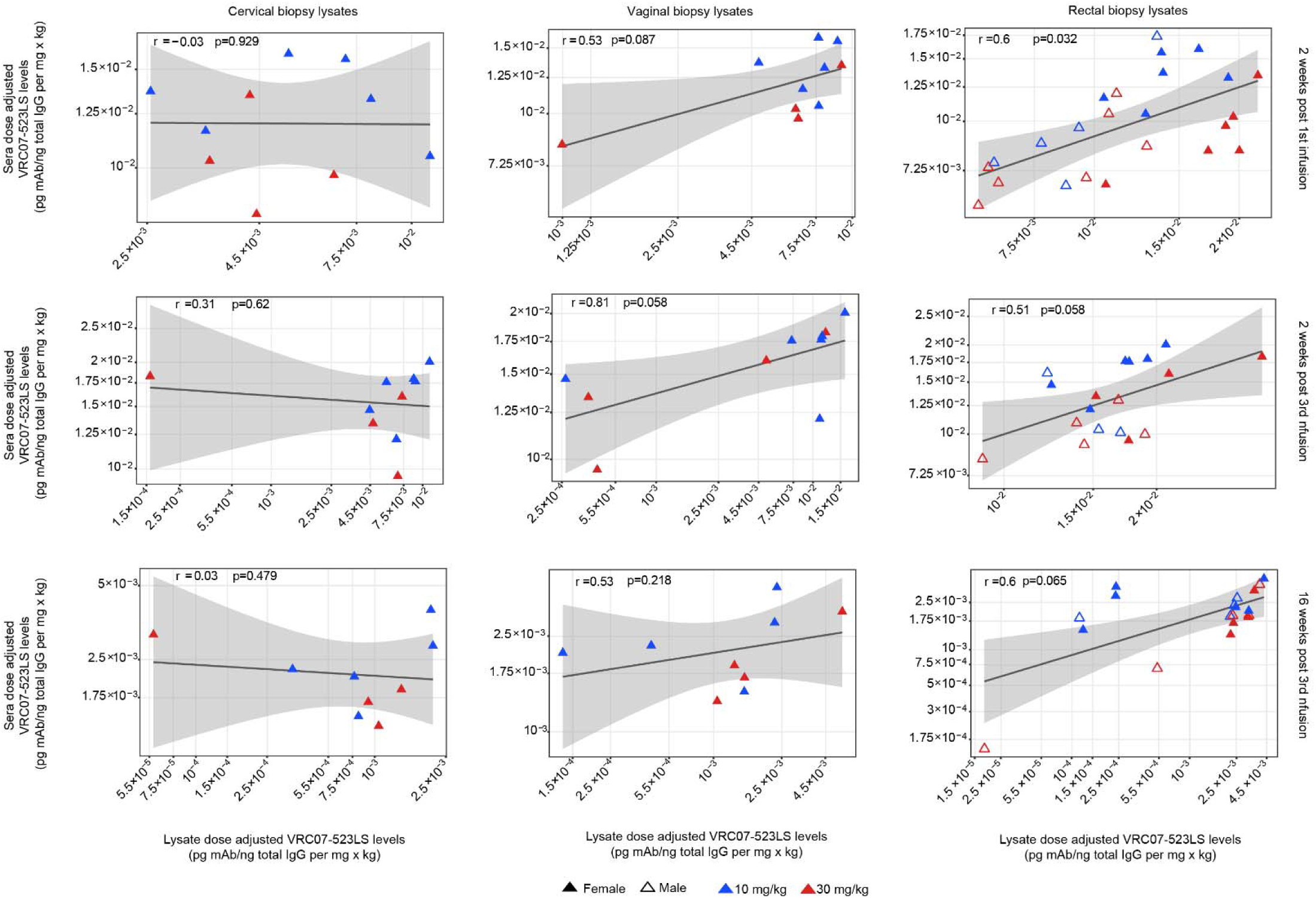
Sera VRC07-523LS levels correlate with levels in rectal and vaginal biopsy lysates but not cervical biopsies. Scatterplot of dose normalized sera VRC07-523LS levels in infused participants receiving 10mg/kg ×3 (blue) or 30mg/kg ×3 (red) with those in cervical (left column), vaginal (center column) and rectal (right column) biopsy lysates. Association between VRC07-523LS levels across tissues or compartments were examined at 2 weeks post 1^st^ infusion (top row), 2 weeks post 3^rd^ infusion (middle row) and 16 weeks post 3^rd^ infusion (bottom row), using Spearman’s rank correlation coefficients. VRC07-523LS concentrations were normalized to total IgG in each compartment (using either reference values for sera or Bioplex measurements for mucosal samples) and divided by the total amount of mAb (mg x kg). Females (filled triangles) provided sera, rectal and cervicovaginal samples; males (open triangles) provided sera, rectal samples and semen. Significant Spearman’s rank correlation coefficients (r) are shown, along with their BH-adjusted p values. The black line indicates a linear regression fitted to the datapoints, and the gray area represents the 95% confidence band of the fitted line.

We then explored the correlations between VRC07-523LS levels in sera and secretions at 2 and 16 weeks post-each infusion **(Figure 6**). Rectal secretions were not assessed because they were below quantitation at all time points **(Figures 3E, 3F**). Semen had a significant correlation at 2 weeks post 1^st^ infusion (r=0.12 p=0.032), 16 weeks after the first infusion (r=66 p=0.038), 16 weeks after the second infusion (r=85 p=0.015) and 16 weeks after the third infusion (r=0.83 p=0.011; **Figure 6 left panels**). Semen trended to correlate with sera at two weeks post second (r=0.85 p=0.17) and third infusions (r=0.67 p= 0.058). Cervicovaginal secretions only showed significant correlation at 16 weeks post-2^nd^ infusion (r=0.83 p=0.008; **Figure 6 right panels**). Overall, rectal biopsies and semen were the compartments best predicted by serum VRC07-523LS levels over time, whereas VRC07-523LS in the female genital tract was more difficult to predict from serum, with correlations restricted to specific compartments and time points.

**Figure 6.**
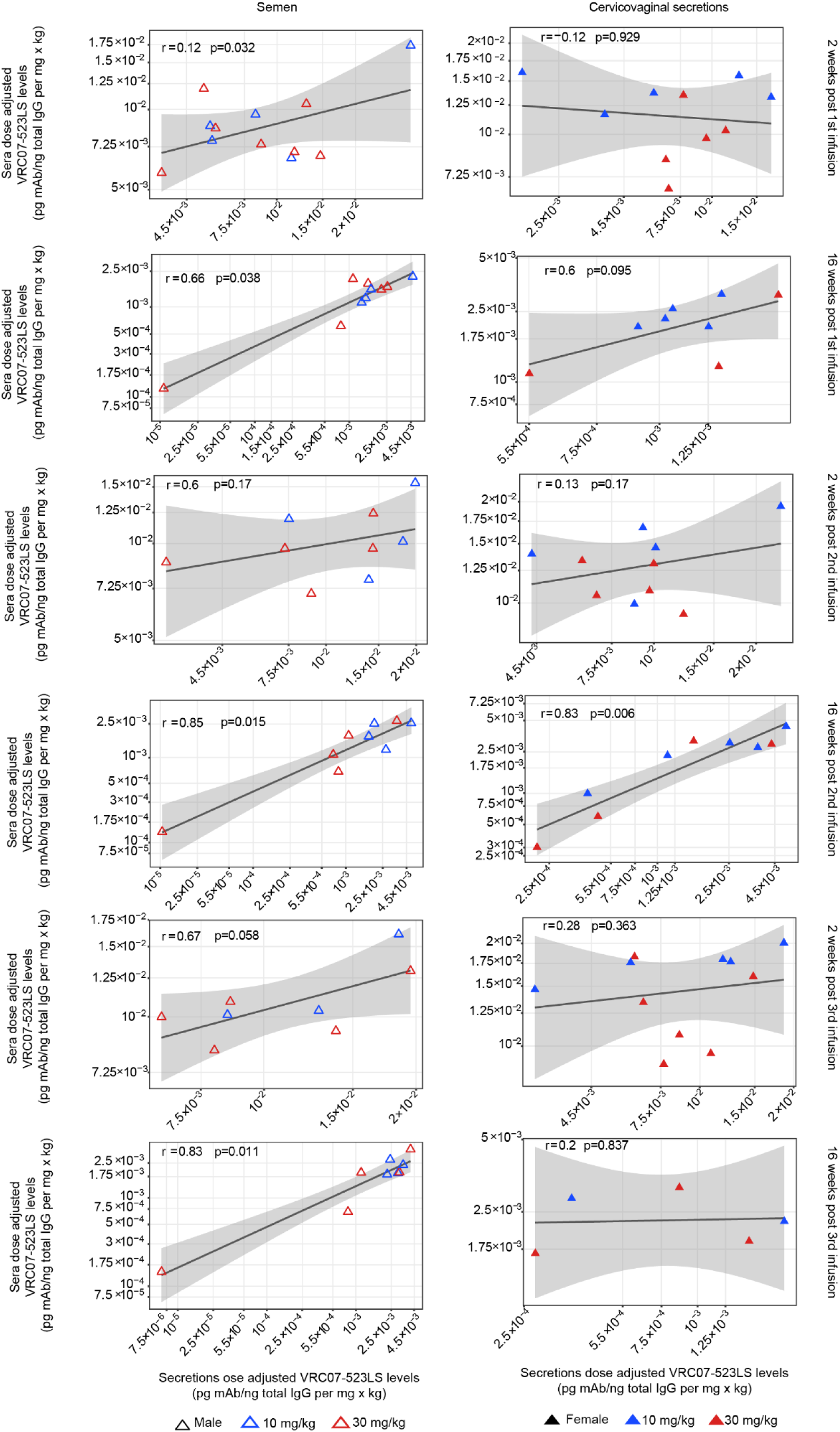
VRC07-523LS levels in sera correlate with levels in semen at 16 weeks post infusion. Dose normalized sera VRC07-523LS levels in infused participants receiving 10mg/kg ×3 (blue) or 30mg/kg ×3 (red) were correlated with those in semen (left column) and cervicovaginal (right column) secretions. Correlations were examined at 2 and 16 weeks after each infusion. VRC07-523LS concentrations were normalized to total IgG in each compartment (using either reference values for sera or Bioplex measurements for mucosal samples) and divided by the total dose of mAb (mg/kg). Females (filled triangles) provided sera and cervicovaginal secretions; males (open triangles) provided sera and semen. Spearman correlation coefficients (r) are shown, along with their BH adjusted p value. The black line indicates a linear regression fitted to the datapoints, and the gray area represents the 95% confidence band of the fitted line.

In the female participants, we also explored the relationship between VRC07-523LS levels among mucosal compartments. Rectal tissue levels of VRC07-523LS did not significantly correlate with cervical biopsy lysates, vaginal biopsy lysates or cervicovaginal secretions at 2 weeks post-1^st^ infusion, 2 weeks post-3^rd^ infusion or 16 weeks post-3^rd^ infusion **(Figure S1**). VRC07-523LS levels in vaginal tissue did not correlate with those in cervical tissue or cervicovaginal secretions **(Figure S2**). However, at 2 weeks post-3^rd^ infusion, there was a correlation trend among VRC07-523LS levels in cervicovaginal secretions and cervical tissue **(Figure S2**).

### VRC07-523LS penetration into mucosal compartments

To compare the levels of VRC07-523LS among different mucosal compartments, we normalized VRC07-523LS concentrations to mAb amount infused (mg × Kg) and total protein. This approach permits including in the denominator protein-rich anatomical compartments devoid of IgG. We and others have previously demonstrated, for example, irregular distribution of mAbs in rectal, cervical and vaginal epithelium (23, 30), so total protein normalization best represents the whole tissue. A summary of protein-normalized values for each compartment is presented in **Table S3**, and overall protein-normalized values showed similar kinetics and correlations as those seen by IgG normalization.

To study VRC07-523LS penetration into each mucosal compartment, we calculated the percent of VRC07-523LS in each compartment as a percent of that present in sera 2 weeks post 1^st^ infusion (**Figure 7A**). There was similar VRC07-523LS penetration into rectal (median 14.8% of serum; IQR 9.7-17.6%), vaginal (median 12.6% of serum; IQR 10.9-18.7%), and cervical tissue (median 12.4% of serum; IQR 8.9-19.2%). Cervicovaginal secretions had the highest VRC07-523LS penetration among secretions (14.0% IQR 7-47.9%) followed by semen (median 1.7% of serum; IQR 0.98%-2.61%). VRC07-523LS penetration into rectal secretions was minimal and lower than the genital tract (median 0.15% of serum; IQR 0.12%-0.2%). No changes to the penetration percentages were observed over time (data not shown).

**Figure 7.**
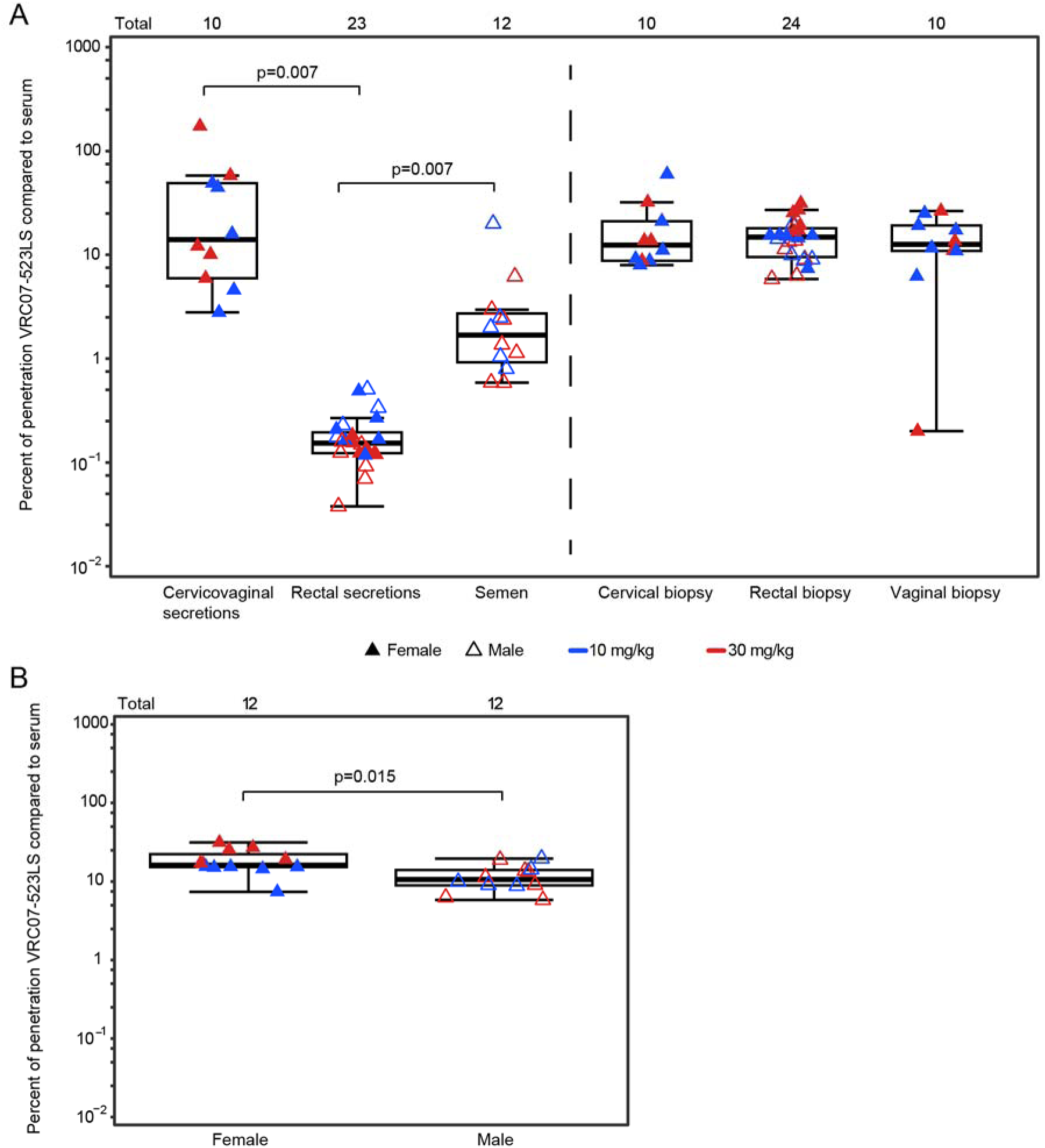
Differences in VRC07-523LS penetration among mucosal compartments. (A) Dose-normalized penetration of VRC07-523LS relative to sera. VRC07-523LS levels in infused participants receiving 10mg/kg ×3 (blue) or 30mg/kg ×3 (red) in each mucosal compartment was expressed as a percent of serum VRC07-523LS levels. VRC07-523LS concentrations were normalized to total protein in each compartment (as measured by QuantIt) to include anatomical compartments where IgG may not reach. Females (filled triangles) provided sera, rectal and cervicovaginal samples; males (empty triangles) provided sera, rectal samples and semen. Data from 2 weeks post 1^st^ infusion was used; similar data was seen at other timepoints. Comparisons of percent of penetration between secretion types and between biopsy types were done using BH-adjusted Wilcoxon signed-rank tests. Only significant comparisons are depicted. Box plots have a thick line defining the median, boxes defining the 25% IQR and 75% IQR and whiskers for the range. (B) Differences in dose-normalized VRC07-523LS rectal biopsy lysate penetration among sexes at 2 weeks post 1^st^ infusion. Box plots have a thick line defining the median, boxes defining the 25% IQR and 75% IQR and whiskers for the range. Comparison of percent of penetration between males (open triangles) and females (filled triangles), adjusting for treatment group, was done using the van Elteren test.

Because we had seen differences in rectal tissue VRC07-523LS levels among males and females (**Figure 3C, 3D**), we also compared their penetration into the rectal compartment (**Figure 7B**). VRC07-523LS penetration among females (median 16%) was higher than that of males (median 10.6%, p=0.015). This result confirmed the sex-specific difference in the VRC07-523LS biodistribution.

## Discussion

This study demonstrates that 10mg/kg and 30mg/kg infusions of VRC07-523LS distribute to multiple mucosal compartments in the rectum and genital tracts. In all compartments where VRC07-523LS was detected, there was a 2-4 fold increase in levels in those who received a 30mg/kg dose versus those who received a 10mg/kg dose, indicating proportionality in scaling up dosages. The LS modification for enhanced durability of VRC07-523LS (14, 15, 23) permitted the detection of the antibody in rectal, cervical and vaginal biopsies, cervicovaginal secretions and semen for at least 4 months in up to 80% of IV-infused participants. This result is encouraging for the formulation and dosing of mAbs for HIV prevention, indicating that VRC07-523LS reaches and persists at the portals of HIV-1 entry.

Similar to other studies using VRC07-523LS (13, 15, 17–22), most participants reported at least one solicited AE, but these were mostly mild or moderate, and resolved promptly. Forty-one percent of the participants (10/24) reported unsolicited adverse events deemed related to the infusion, but they were not associated with the dose of mAb administered. Most IRR and mAb reactions were mild, resolved without intervention and did not recur with a second infusion. No evidence of ADA elicitation was noted after infusions. Overall, VRC07523-LS was safe and well-tolerated.

This phase 1 clinical trial yielded several key findings that have implications for the design of future mAb efficacy studies. First, we detected VRC07-523LS in rectal biopsies from both female and male participants, whereas the levels were minimal in rectal secretions. This result indicates that sampling of VRC07-523LS antibodies in rectal secretions, although less invasive than biopsies, would not accurately represent the mAb distribution in intestinal tissue. It might also suggest that VRC07-523LS may be quickly degraded in rectal secretions or may be more efficiently recycled back into tissue, as both VRC01 and VRC01LS were detected in rectal secretions at 2 weeks post-infusion in other studies (23, 32).

A second finding is the observation that levels of VRC07-523LS in rectal biopsies differ by sex, with females having 1.44-fold higher levels of VRC07-523LS than males. This difference was not impacted by differences in the day of collection, and could be observed after dose, body weight, IgG or total protein normalization. Other therapeutic antibodies, such as anti-CD20 and anti-tumor necrosis factor (TNF) mAbs, have shown sex-specific differences in pharmacokinetics and efficacy in the gastrointestinal tract (42–46). It is therefore possible that increased rectal mAb levels among females could be beneficial for HIV prevention; in the US a modeling study indicated 41% of infections among low-income women could be attributed to practicing receptive anal sex (47). Interestingly, males had higher blood VRC01 levels than females in the AMP trials (48, 49), although prevention efficacy among female and male participants had overlapping confidence intervals (11). Thus, it is possible that sex-specific differences in rectal mAb biodistribution could contribute to the protection of females and further studies are needed to evaluate VRC07-523LS-mediated protection in both sexes.

Third, rectal tissue levels and semen demonstrated some correlation of VRC07-523LS levels with those in serum that were visible after single and multiple infusions and at 2 and 16 weeks post-infusion. Further modeling might permit prediction of mAb levels in these compartments based on serum levels and facilitate determination of mAb pharmacokinetics at these sites.

Fourth, VRC07-523LS was also found in most female participants’ cervical biopsies, vaginal biopsies and cervicovaginal secretions, indicating distribution and durability in the FGT. Levels of VRC07-523LS in vaginal biopsy lysates were mostly correlated at 2 weeks post-infusion; those in cervicovaginal secretions showed stronger correlations at 16 weeks post-infusion, and no correlations were seen with cervical tissue lysates. The results could indicate different mechanisms regulating the mAb distribution in these compartments, such as the distribution differences among monolayered and multilayered epithelium (23, 30). They may suggest that more than 2 weeks might be required to equilibrate the cervicovaginal VRC07-523LS concentrations with serum, as the correlations were stronger at 16 weeks vs. 2 weeks post infusion.

We do not believe our findings for cervical lysates are due to using different methods of IgG normalization and VRC07-523LS quantitation in sera and mucosal samples, as correlations were observed for rectal tissues, vaginal tissues and sera that were processed identically. In addition, the correlation pattern for IgG-normalized samples was confirmed with protein-normalized data, which did not use reference values for serum. We do not think this is due to different efficiency in the extraction from the FGT, since the VRC07-523LS levels are normalized by internal amounts of IgG and protein also extracted and measured within the mucosal samples. And we also conducted spiking experiments in the different mucosal matrices, to demonstrate accurate recovery in all the mucosal samples. It is possible that the lack of correlation between cervical tissues and serum is due to the infusions not being timed with respect to the menstrual cycle, as antibody levels can vary during contraceptive, proliferative, ovulatory and luteal phases (50–53). Unfortunately, our cohort of females was small and used different hormonal and non-hormonal contraceptives; the number who did not use hormonal contraceptives were insufficient to assess differences in VRC07-523LS across the menstrual cycle phase.

Fifth, our study of VRC07-523LS penetration demonstrated that protein-normalized VRC07-523LS levels vary among secretions, with cervicovaginal VRC07-523LS representing 14.0% of serum, semen VRC07-523LS ratios being less than 1.7% of serum, and rectal secretion ratios being 0.15%. It remains to be determined whether any of these levels of mAb could mediate HIV-1 neutralization, but if so, it is possible that neutralization of HIV in the lumen of the FGT, due to higher cervicovaginal concentrations, could cover more viruses with broader neutralization sensitivities than the secretions in the rectal or the urethral lumen. In the rectal compartment, early antibody mediated protection may need to occur in the mucosal tissue, where the penetration is 14.8%, or with the aid of serum/tissue mAbs that reach the lumen with the trauma of receptive anal sex.

Our study has several limitations. Because we sampled mucosal compartments at only two time points after each infusion, we were unable to estimate PK parameters, such as elimination half-life for the blood and mucosal compartments, without compartmental modeling. Our study examined 10mg/kg and 30mg/kg VRC07-523LS and determined that the mAb levels in mucosal tissue and secretions last at least 4 months, mimicking the design of repeated delivery in mAb combination trials (22). Our findings indicate that the dosages used in mAb combination studies (20mg/kg every 4 months) would lead to detectable VRC07-523LS in mucosal tissue and genital secretions in most participants enrolled in HVTN130/HPTN089 (testing PGT121, VRC07-523LS, and PGDM1400LS; NCT03928821) and HVTN136/HPTN092 (testing VRC07-523LS and PGT121414.LS; NCT04212091) throughout the dosing period. Extrapolating to larger and smaller doses of VRC07-523LS and assessing the mAb delivery every 6 months, such as those being tested in HVTN206/HPTN114 (NCT06812494), requires population PK modeling, which will be conducted in future work, and accounts for the visit window intervals of each infusion.

Despite our sensitive methodology for detection of antibodies, our study is limited in its ability to evaluate whether the levels of mAb could prevent mucosal infection. There is currently no predicted neutralization 80% inhibitory dilution titer (PT80) for mucosal concentrations, only for serum levels (54) (REF). No additional samples were collected for histologic assessment of the sub-anatomical localization of VRC07-523LS within the rectal and cervicovaginal mucosa nor to test the mAb function in ex-vivo HIV-1 challenges. Nevertheless, the levels seen in mucosal tissue are higher and more durable than those observed after VRC01 infusions in all mucosal compartments from the HVTN116 study (NCT02797171) (23) and were 10mg/Kg and 30mg/Kg VRC01 doses demonstrated partial protection against VRC01-sensitive viruses (11) (REF). Mucosal and serum levels of VRC07-523LS are slightly lower than the mAb levels observed after VRC01LS infusions (23), highlighting that regardless of the LS modification, the antibody charge and glycosylation can affect the turnover and transport of mAbs from blood into tissues (38, 55, 56). Additionally, the cohort was small, preventing some ancillary comparisons, such as the impact of the menstrual cycle phase in the mAb levels within the FGT.

Despite its limitations, this study demonstrates the persistence of VRC07-523LS in multiple mucosal compartments for at least four months, suggesting its potential for prevention at the portals of HIV entry involved in sexual transmission. Our results also highlight that the rectal and genital tracts differentially regulate the distribution of the mAbs, with different penetration in secretions in these compartments. Understanding these properties may contribute to optimizing the dosing and efficacy of mAbs for prevention of HIV-1.

## Methods

### Participants and study design

In the HVTN 128 study, 28 healthy adults without HIV, aged 18 to 45 years old, were enrolled between 29 January 2019 and 17 September 2019 at clinical sites in Boston and Seattle (**Figure 1**). Participants eligible for the study were 18-50 years of age, in good general health, willing and able to provide informed consent, with access to the clinical sites, not enrolled in another study or having received investigational products in the past month, and willing and able to provide mucosal samples and follow abstinence requirements after collection. They were willing to receive HIV acquisition counseling and test results and were determined by the study staff to have a low likelihood of acquiring HIV. Participants were excluded if they had previously received a mAb for HIV, an HIV vaccine, or other mAb therapies. Conditions that could interfere with safety assessments or increase the risk of mucosal sampling were exclusionary. Females were pre-menopausal, not pregnant, and not breastfeeding; with no history of HPV verified by medical records or assessed with a Pap smear prior to enrollment, without hysterectomy or bilateral oophorectomy, without genital conditions preventing cervicovaginal sampling, and willing to use effective contraception during study conduct. The protocol details can be found in the supplemental material. Recruitment was conducted from 18 January 2019 to 17 September 2019 and included online recruitment portals and community outreach events.

Enrollment was simultaneous with baseline biopsy collections, 14 days prior to first study product administration. At baseline, biopsies and mucosal secretion specimens were collected to serve as negative controls (uninfused samples), and to assess both the participants’ acceptability of the mucosal procedures and their fitness to continue with collections.

VRC07-523LS infusions were administered at the clinical sites over 15 to 60 minutes. Blood and mucosal collections had two-week collection windows (baseline, 1-2 and 15-16 weeks post-infusion); for simplicity, these intervals are referred as 0, 2, and 16 weeks post-infusion, respectively. In accordance with COVID-19 precautions to maintain social distancing, certain clinic visit procedures and data collection were performed remotely. In-person clinic visits were required only for physical exams, point-of-care testing, collection of biological samples, or administration of mAb infusions. VRC07-523LS infusion visits had a 17-day window per protocol; however, to address the impact of the COVID-19 pandemic on in-person visits and the need to reduce both staff and participant time at the clinic, the protocol was modified and visit windows for the 3^rd^ infusion were expanded to 120 days to provide more flexibility in scheduling mucosal collections after the last infusion visit. In practice, the 3^rd^ infusion visit was conducted 15-33 weeks after the second infusion visit. Mucosal secretion and biopsy samples were collected at predetermined time points throughout the study. Male participants provided semen, rectal secretions, and rectal biopsies. Female participants provided cervicovaginal and rectal secretions, as well as cervical, vaginal and rectal biopsies (57).

### Outcomes

The primary objective was to evaluate the safety and tolerability of VRC07-523LS administered at 10mg/kg and 30mg/kg by IV infusion every 4 months. This objective was assessed systematically by the outcomes of solicited local and systemic signs and symptoms, as well as clinical tests (including blood cell counts, serum creatinine, alanine aminotransferase, blood in urine). Additionally, unsolicited AEs were assessed at each study visit.

Secondary objectives included 1) determining if the VRC07-523LS reaches the mucosal compartments (measured by levels of VRC07-523LS in secretions and tissues); 2) comparing dose regimens of VRC07-523LS for their ability to sustain mucosal mAb levels at serial time points post-repeat administration (also measured by levels of VRC07-523LS); 3) examining the correlations between VRC07-523LS levels in serum and mucosa; and 4) assessing whether ADA were present after infusions. Exploratory objectives examined social impacts of trial participation and tolerability of musical biopsies.

### Ethics Approvals

All participants signed a written informed consent document and local institutional review board (IRB) oversight was provided throughout the study. Study participants also participated in the decision to continue or terminate study product and sample collections. The IRBs at Brigham and Women’s Hospital (Partners Human Research Committee #2018P002560), Duke University (Pro00093087), Dartmouth College (STUDY00031652) and Fred Hutchinson Cancer Center (IR# 8776) approved all studies and procedures. Study participants were compensated for their time and transport to the clinic.

The trial was registered in ClinicalTrials.gov on 2018-11-08 under NCT03735849 (https://clinicaltrials.gov/study/NCT03735849). The trial was designed in collaboration with a community advisory board with community advisors on the protocol team. This is the primary report of the study and no additional publications have been linked to the registry.

### Safety assessments

Following infusion, participants remained at the study site for a 60-minute observation period post-first infusion and 25-60 minutes following each subsequent infusion. During the observation period, participants were monitored to assess for solicited local and systemic AEs, including pain and/or tenderness at the administration site, fever, malaise and/or fatigue, myalgia, headache, chills, arthralgia, nausea, urticaria, non-exertional dyspnea, non-exertional tachycardia, generalized pruritus, facial flushing, and unexplained diaphoresis. Participants subsequently completed daily diary entries to document these solicited AEs for three consecutive days following infusions. The unsolicited AE reporting period was from study enrollment of a trial participant to completion of the safety contact two weeks after the last biopsy collection at Week 50. Participants experiencing AEs were allowed to receive treatment for the conditions, however they were not pre-medicated before receiving subsequent infusions.

Focused physical examinations and laboratory assays (complete blood count with differential, serum creatinine, serum alanine aminotransferase, urine dipstick, urine pregnancy testing, and HIV antibody testing) were performed for safety monitoring at baseline and 2 weeks after each infusion. HIV prevention counseling was performed at each visit. Additionally, participants were tested for syphilis, chlamydia, gonorrhea, and from female participants, *Trichomonas vaginalis*, bacterial vaginosis, yeast, Pap smear and a blood hormone panel (estradiol and progesterone).

All AEs were graded according to the Division of AIDS (DAIDS) Table for Grading the Severity of Adult and Pediatric Adverse Events, Corrected Version 2.1, July 2017 (58), with specific exceptions (**Table S3**) including for IRRs. Safety was monitored by the HVTN 128 Protocol Safety Review Team and HVTN Safety Monitoring Board throughout the trial.

### Serum Collection and Processing

Peripheral blood was drawn into BD Vacutainer serum separator tubes. Blood serum without dilution was harvested by centrifugation, and stored in aliquots at -80°C.

### Anti-drug antibodies (ADA)

ADA to VRC07-523LS were identified using a electrochemiluminescent bridging assay (59) in which complexes of Biotinylated and SulfoTagged VRC07-523LS formed by the presence of ADA are detected and quantified on streptavidin functionalized plates for detection in the Meso Scale Diagnostics (MSD™) instrument. During assay qualification, positivity cut points were established and utilized to determine whether a sample was ADA positive as defined by positivity in both ADA screening and confirmatory (specificity) assays based on relative light unit signal intensity and the degree of signal suppression in the presence of competition by unmodified drug, respectively (59).

In each assay, positive and negative controls were employed, all samples were tested in duplicate, and test results for individual samples and plates met pre-defined acceptance criteria. Sera obtained from all participants infused were assayed at baseline (n=24), and 16 weeks post 1^st^ (n=21), 2^nd^ (n=22) and 3^rd^ infusion (n=20) at a 1:1 dilution. Longitudinal ADA testing profiles were used to identify treatment-induced or pre-existing ADA.

### Binding Antibody Multiplex Assay (BAMA) for VRC07-523LS in Sera

VRC07-523LS concentrations in participant serum were measured using a validated anti-idiotype assay, as previously described (15, 41). Briefly, NeutrAvidin (Thermo Scientific, Cat# 31000) was covalently coupled to carboxylated magnetic beads (MagPlex, Luminex), which was followed by the addition of a biotinylated goat anti-mouse IgG Fc antibody (Invitrogen, Cat# A16094). Lastly, the 5C9 anti-idiotype monoclonal antibody (VRC) was bound and oriented to freely bind to the paratope of VRC07-523LS. Serum samples were diluted in assay diluent and added to the magnetic beads within a 96-well plate; samples and controls were tested in duplicate. Bound VRC07-523LS was detected using a goat anti-human IgG Fc-PE antibody (SouthernBiotech, Cat# 2014-09). Magnetic beads were collected and read using a Bio-Rad 200 system (BioRad, Hercules, CA). The readout is background-subtracted mean fluorescence intensity (MFI).

VRC07-523LS standard curves were included on each 96-well assay plate to quantify VRC07-523LS in human test samples. Standard curves were fitted using 5-PL logistic regression to convert fluorescence intensity signal to VRC07-523LS concentration. Each assay run contained duplicate wells containing HIV-1 seronegative normal human reference serum and negative control beads to ensure specificity of binding (CH58 [an irrelevant mAb] and blank beads).

Baseline serum concentrations below the lower limit of quantification (LLoQ = 0.0457 μg/ml) were imputed as LLoQ/2 for comparisons and graphing. Normalization of serum VRC07-523LS to total IgG used median reference levels of IgG in healthy US populations (1165 mg/dL) (60).

### Semen Collection and Processing

Participants’ ejaculate was placed in a urine cup, mixed with 2.5 mL of RHLPSN media (RPMI 1640 with 25mM HEPES buffer and L-glutamine [Gibco] 100 U/mL penicillin and 100 U/mL streptomycin, 200 U/mL of nystatin [Sigma]), and transported on ice(61). Within 3 h of collection, semen was allowed to liquify for 20 min at room temperature, then centrifuged at 800 × g for 10 min to separate spermatozoids from the fluid. The fluid was collected, received Protease Inhibitor Cocktail I (PI1; Calbiotech) to a final concentration of 1×, and was aliquoted and stored at -80°C until assayed.

### Rectal Secretion Collection and Processing

Participants were instructed to abstain from use of any rectal or perianal products for 48 h prior to the study visit to prevent any mucosal injury. To collect secretions, an OriCol balloon device (Origin Sciences) was inflated to 30cc inside the rectum, held for 10 seconds, removed and processed (57). Briefly, 1 mL of RHLPSN media was immediately poured into the balloon and transported on wet ice. Within 2 h of collection, the rectal balloon inner surface was washed with media 5 times to remove any attached secretions and stool. The diluted sample was collected and centrifuged at 16,000 × g for 5 min at 4°C. The clarified supernatant was supplemented with 1× PI1, aliquoted and stored at -80°C until assayed.

### Cervicovaginal Secretion Collection and Processing

Female participants were tested for pregnancy and instructed not to insert anything into the vagina for 48 h prior to sample collection. If participants were menstruating or spotting, the collection was delayed, if possible, within the visit window.

Two menstrual cups (Instead Softcup, Flex Company) were collected from female participants: one inserted into the vagina for 1−6 h; a second menstrual cup inserted to collect additional fluid for 10−15 min. Menstrual cups were placed immediately into separate 50 mL conical tubes and maintained on wet ice until processing. Within 4 h of cup removal, each 50 mL conical was centrifuged at 805–810 × g for 10 min at 20–25 °C to force most of the secretions off the cup and into the tube. Residual secretions were scraped from the cup into each tube. The collected sample was centrifuged again at 805–810 × g for 5 min at 20–25°C to separate the fluid phase from the mucus. The fluid phase was collected, measured, and aliquoted on ice and frozen at -80°C.

For VRC07-523LS, total IgG, and total protein assays, cervicovaginal secretion fluid aliquots were diluted two-to-four-fold in ice-cold RHLNPS media containing PI1 and then centrifuged at 16,000 × g for 3 min at 4°C to pellet residual solids. The clarified cervicovaginal secretions were transferred into new cryovials and stored at 4°C.

### Biopsy Collection and Processing

In addition to the requirements for secretion collections, for biopsy collections the participants must not have taken antithrombotic or anticoagulants prior to sampling and were instructed to abstain from inserting substances or objects for 5 days after collection, to prevent any mucosal injury. Two rectal biopsies were collected at each sampling visit using a radial jaw 4 sigmoidoscopy tool (Boston Scientific) (23).

Female participants were also asked to abstain from inserting substances or objects for 7 days after biopsy collection from the FGT. Two vaginal biopsies and two cervical biopsies were collected using a half-bite from a Baby Tischler biopsy forceps (Wallach Surgical Devices, McKesson Medical Catalog #255636EA), avoiding areas of ectopy.

Individual biopsies were placed into an empty tube, flash frozen in dry ice and stored at -80°C. Each frozen biopsy was homogenized in 500μL of ice cold RHLPSN media with 1× PI1, using a BeadBug homogenizer (Benchmark Scientific). Biopsy homogenates were clarified by centrifugation (16,000 × g for 2 min at 4 °C). The clarified homogenates were transferred into new cryovials and stored at -80°C until use.

### Hemoglobin (Hb) ELISA Measured in Secretions

In semen, rectal secretions, and cervicovaginal secretions, hemoglobin was quantitated as a measure of blood contamination. Hemoglobin levels were measured using the Human Hemoglobin ELISA Kit (Immunology Consultants Laboratory, Inc, Cat# E-80HM) on a BioTek Synergy plate reader. Secretion samples were tested at a 1:150 dilution. Samples with hemoglobin concentrations exceeding 10,000 ng/mL were deemed blood contaminated and excluded from analysis during quality control.

### Total IgG in mucosal samples

The Bio-Plex Pro™ Human Isotyping Assay (Bio-Rad Laboratories, Inc., Cat# 171A3100M) was used to measure IgG concentrations in mucosal samples. The commercially available kit provides magnetic beads, detection antibodies, standards, controls, and reagents for detecting human IgG1, IgG2, IgG3, IgG4, IgA, and IgM. Samples were diluted in the kit-provided assay buffer, plates were washed with the kit-provided wash buffer, and secondary detection antibodies were added per instructions. Magnetic beads were collected and read using a Bio-Rad 200 system (BioRad, Hercules, CA). The readout is background-subtracted MFI. Kit-supplied standard curves were fitted using 5-PL logistic regression to convert fluorescence intensity signal to isotype specific concentration.

Total IgG was computed by adding the measured concentrations of IgG1, IgG2, IgG3, and IgG4. Any missing subclass was treated as zero for the purpose of calculating total IgG. If all IgG subclasses were less than 48 ng/mL after accounting for dilution, the sample was treated as not collected or no sample recovered.

### Total Protein

The Quant-iT™ Protein Assay Kit (Invitrogen, Cat#Q33210) was used to measure the total protein in all mucosal samples. The commercially available kit provides concentrated assay reagents, dilution buffer, and pre-diluted BSA standards. Following package insert instruction, diluted reagent was loaded into the wells of a 96-well microplate, and 1.5 µL of sample were used for quantitation. The reaction was measured by fluorescence on a BioTek Synergy plate reader.

The last recoverable BSA standard curve point was considered the LLoQ. For graphing and analysis, if concentration <0.167 mg/mL, then it was assigned as 0.5 × 0.167 mg/mL.

### VRC07-523LS in Mucosal Samples

Using the proprietary Single Molecule Counting (SMC) Capture Antibody Labeling Kit, anti-idiotype 5C9 antibody was labeled and subsequently conjugated to magnetic microparticle beads. Mucosal samples, along with standards and control materials, were added to the 5C9-conjugated magnetic microparticle beads and incubated for a defined period to enable capture of the VRC07-523LS analyte. Using the SMC Detection Antibody Labeling Kit, anti-human IgG1 Fc (Thermo Fisher Scientific Cat# MH1015, RRID: AB_10374441) secondary detection antibody was labeled with a fluorophore. The captured VRC07-523LS was detected using the labeled secondary antibody, forming a sandwich complex in which VRC07-523LS was bound between the 5C9 capture antibody and the anti-Human IgG1 fluorescently labeled detection antibody. Following incubation, unbound material was removed by a wash step. The sandwich complexes were broken apart by the addition of an acidic elution buffer. Released detection molecules, which were now proportional in quantity to the analyte (VRC07-523LS), were quantified by fluorescence detection using the SMCxPro instrument.

Study mucosal samples and controls were assayed in triplicate. When feasible, all samples of a given specimen type collected from the same participant were batched within the same assay run to minimize batch effects on PK trajectories. VRC07-523LS standard curves were included on each assay plate to quantify VRC07-523LS in participant mucosal samples. Standard curves were fitted using 5-PL logistic regression to convert fluorescence response to VRC07-523LS concentration. Serially diluted spiked positive control material and blank assays wells served as positive and negative controls, respectively.

VRC07-523LS results were reported in pg/mL. For results under the lower limit of detection (LLoD) and sample type specific lower limit of quantification (LLoQ), they were imputed at lower limit of quantification (LLoX) / 2 where LLoX is minimum (LLoQ, LLoD).

VRC07-523LS concentrations were normalized using total protein or total IgG. Body-weight adjustment was performed by dividing the IgG- and protein-normalized VRC07-523LS levels by the body weight at baseline. Dose-amount adjustment was performed by dividing the IgG- and protein-normalized VRC07-523LS levels by the body weight at baseline multiplied the dose amount of the products (10 mg/kg VRC07-523LS or 30 mg/kg VRC07-523LS). The % penetration into different mucosal compartments was calculated as the protein-normalized VRC07-523LS level in each of the mucosal specimen type divided by that in serum, multiplied by 100%.

## Statistical Methods

### Sample Size, Randomization and Blinding

The targeted sample size was selected to address the primary objectives of the study with reasonable precision. The goal of the primary safety evaluation was to identify safety concerns associated with study product administration. All participants who received at least one product administration were included in this analysis. The ability of the study to detect SAEs can be expressed by the true event rate above which at least 1 SAE would likely be observed and the true event rate below which no events would likely be observed. Specifically, for each treatment group of size n = 12, there is at least 90% chance of observing at least 1 event if the true rate of such an event is 17.5% or more; and there is at least 90% chance of observing no events if the true rate is 0.87% or less. For both groups combined (n = 24), there is at least 90% chance of observing at least 1 event if the true rate of such an event is 9.2% or more; and there is at least 90% chance of observing no events if the true rate is 0.43% or less.

Another primary objective of the study was to assess the association between the levels of VRC07-523LS measured in serum and in mucosal secretions and tissues. With n = 12 participants (e.g., within a particular treatment group), the study has almost 77% power to detect a significant association between measurements if the true value of the correlation coefficient is 0.7 or higher. With n = 6 participants (e.g., a correlation analysis restricted to a specific sex category within a particular treatment group), the study has > 77% power to detect a significant association between measurements if the true value of the correlation coefficient is 0.9 or higher.

Participants enrolled in the study at the first biopsy collection. Only participants who remained in the trial after the completion of the first biopsy visit were randomized. Accrual continued until 24 participants received their first study product administration. Participants were randomized between Groups 1 and 2. The randomization sequence was obtained by computer-generated random numbers and provided to each HVTN Clinical Research Center (CRS) through the Statistical Data Monitoring Center (SDMC) via a Web-based randomization system. Randomization was stratified by sex to ensure balance across groups and was done in 2 blocks of size 4 and 3 blocks of size 2 for males, and 2 blocks of size 4 and 4 blocks of size 2 for females. The study was open label with laboratory staff blinded to group assignment. Participants were enrolled by CRS staff. Clinicians involved in participant screening did not have access to the randomization sequence. When a participant was randomized, the CRS pharmacist would be alerted and log into the web-based randomization system to ascertain which group the participant had been assigned to. Data analysts and the protocol safety team had access to treatment group assignments.

## Statistical Analysis and Comparisons

For continuous readouts, we used the Wilcoxon rank-sum test to compare their distributions between independent groups and Wilcoxon signed-rank test to compare their distribution between study visits within treatment groups. Comparisons of independent groups (e.g., sex) controlling for categorical variables (e.g., treatment group) were performed using the van Elteren’s test. Linear mixed-effects regression analyses were performed to describe log-transformed concentrations as a function of time since the most recent infusion, sex, and treatment group. Linear regression models were built to describe association between levels of VRC07-523LS across tissues and/or compartments within study visits. Spearman’s rank correlation coefficients were computed to quantify associations between levels of VRC07-523LS across tissues and/or compartments within study visits. P values were adjusted for multiple comparisons by controlling the false discovery rate (FDR) using the Benjamin-Hochberg procedure (62).

## Statistical Analysis Plan

The full statistical analysis plan (SAP) will be provided upon request.

## Data Sharing

Full data will be provided upon manuscript acceptance at https://dataverse.harvard.edu/dataverse/hvtn128

## Acknowledgements

Thanks to all the study participants for their generous contributions. In addition to the authors, the members of the HVTN 128 Study Team are: April K. Randhawa, Ramey Fair, Jessica G. Andriesen, Elle M. Sanders, Gail Broder, Kim Louis, Richa Chaturvedi, Elvin J. Fontana-Martinez, Jane A. Kleinjan, Michael S. Seaman, and Raphael Dolin. Thanks to Stephen Voght for proofreading the manuscript.

JAJ, JAG, KD, JC, JM, conducted all sample collections and clinical evaluations. LRB, MJM and SRW supervised the clinical sites involved in the study. JAW and LLP were DAIDS-appointed medical officers and part of the safety team; LG represented the DAIDS manufacturer of the mAb. CAP, MAA, SR, documented and analyzed safety measurements. SRW, CAP, MPL, SR, JAW and MAA designed the study. GDT, KES, JH, KC, AS directed and optimized VRC07-523LS measurements and conducted VRC07-523LS, protein and IgG quantitation. MEA, JAW supervised and conducted ADA measurements. OH, SC conducted and supervised the statistical analysis. MPL wrote the manuscript; MDM, CAP, KES OH, SC, LLP and SRW edited the manuscript.

