## Supplemental Material for "Anti-HIV-1 VRC07-523LS persists in human mucosal tissue for at least four months after intravenous administration (HVTN 128)"

| **HVTN 128 Study Team** | |
| --- | --- |
| Stephen R. | Walsh |
| Maria | Lemos |
| Carmen A. | Paez |
| Ollivier | Hyrien |
| Jane A. | Gwira |
| Julie | Ledgerwood |
| Lucio | Gama |
| On | Ho |
| Laurie | Rinn |
| Elvin | Fontana-Martinez |
| Julie | Czartoski |
| Tasia | Baldwin |
| Ray | Allmond |
| Oladapo | Alli |
| Justine | Beck |
| Maija | Anderson |
| Shelly | Ramirez |
| Claire | Chapdu |
| Lisel | Koepl |
| Jessica G. | Andriesen |
| April | Randhawa |
| Xue | Han |
| Ramey | Fair |
| Gail | Broder |
| Kim | Louis |
| Richa | Chaturvedi |
| Kelly | Seaton |
| Jack | Heptinstall |
| Shiyu | Chen |
| Kelvin | Chiong |
| Angelina | Sharak |
| Laura L. | Polakowski |
| Hannah | Jin |
| Jennifer A. | Johnson |
| Jon A. | Gothing |
| Jane A. | Kleinjan |
| Khady | Diouf |
| Michael S. | Seaman |
| Maurine D. | Miner |
| Janine | Maenza |
| Lindsey R. | Baden |

| | |
| --- | --- |
| M. Juliana | McElrath |
| Georgia | Tomaras |
| Joshua A. | Weiner |
| Margaret E. | Ackerman |
| Katherine S. | Axelrod |

**Supplemental Tables**

#### Table S1: HVTN 128 Related Unsolicited Adverse Events (UAEs), Infusion Related Reactions (IRR) and Antibody (mAb) Reactions reported during the study

| | Related UAE, IRR or mAb reaction | Infusion Visit Day | Onset* | Symptoms | Duration* | Treatment | Recommendations after Investigator, PSRT and SMB Review and Additional Notes** |
| --- | --- | --- | --- | --- | --- | --- | --- |
| **Participant 128-18**<br>10 mg/kg IV x3 | IRR | Day 0 (W0) | 30 minutes after infusion | Mild headache, nausea, hypotension, non-exertional tachycardia, Moderate chills | 60 minutes | None | Acceptable to re-infuse.<br><br>ADA negative pre and post-infusion |
| | Unsolicited AEs | D112 (W16) | Within 60 minutes after infusion | Mild “feeling cold” | Within 24 hours | None | Participant retrospectively noted this event. PSRT didn’t review this event before W32 infusion. |
| | IRR | D224 (W32) | 28 minutes after infusion | Mild nausea, vomiting, chills, and muscle stiffness | 40 minutes | None | Continue SPA as scheduled in other participants in the study as the IRR was considered mild |
| **Participant 128-24**<br>10 mg/kg IV x3 | IRR | D0 (W0) | Within 2 hours | Mild nausea, fatigue/malaise, chills and myalgia | Within 14 hours | None | Acceptable to re-infuse. Participant received infusion at D112 (W16) and didn’t report any Unsolicited AEs, IRRs or mAb reactions.<br><br>ADA positive previous to infusion**<br><br>ADA negative post infusion |
| | mAb reaction | D224 (W32) | Within 2 hours | Mild chills | 35 minutes | None | Continue SPA in other participants in the study as scheduled.<br><br>ADA negative** |

| | | | | | | | |
|---|---|---|---|---|---|---|---|
| | | | | | | | ADA negative post infusion |
| **Participant 128-37**<br>10 mg/kg IV x3 | mAb reaction | D0 (W0) | During infusion | Mild oropharyngeal itching (oral pruritus) | 40 minutes | Cetirizine PO<br>Infusion was stopped and restarted at a lower rate. Infusion was completed. | Acceptable to re-infuse. Participant received infusions at D112 (W16) and D224 (W32) and didn’t report any Unsolicited AEs, IRRs or mAb reactions.<br><br>ADA positive previous to infusion**<br><br>ADA negative post infusion |
| **Participant 128-25**<br>30 mg/kg IV x3 | IRR | D0 (W0) | 4 minutes after infusion completed | Mild non-exertional dyspnea and non-exertional tachycardia | 60 minutes | Albuterol Inh x1 | Permanently discontinued infusions and follow up for safety as the participant was deemed not eligible due to pre-existing asthma.<br>ADA positive previous to infusion**<br>ADA negative post infusion |
| **Participant 128-22**<br>30 mg/kg IV x3 | Unsolicited AE | D0 (W0) | 50 min after infusion | Mild localized pruritus at right upper arm and right side of the neck. | 15 minutes | No treatment | Acceptable to re-infuse the participant with slow infusion rate (60 minutes)<br><br>ADA positive previous to infusion**<br>ADA negative post infusion |
| | IRR | D112 (W16) | 3 minutes after infusion | Felt cool unknown severity grade<br>Mild rigor.<br>Moderate headache and generalized myalgia. | 15 minutes | Acetaminophen<br>Ibuprofen | Acceptable to re-infuse the participant with slow infusion rate (60 minutes). Participant received infusion at D224 (W32) and didn’t report any Unsolicited AEs, IRRs or mAb reactions<br><br>ADA negative pre and post infusion |
| **Participant 128-04**<br>30 mg/kg IV x3 | IRR | D112 (W16) | 3.5 hours after infusion | Mild fever<br>Moderate headache, malaise/fatigue, chills | 1 hour | None | Acceptable to re-infuse the participant with slow infusion rate (60 minutes). Participant received infusion at D224 (W32) and didn’t report any Unsolicited AEs, IRRs or mAb reactions<br><br>ADA negative pre and post infusion |
| **Participant 128-31**<br>30 mg/kg IV x3 | IRR | D112 (W16) | 30 minutes after infusion | Mild non-exertional hypotension, non-exertional | 5 min-24 hours | Cetirizine PO | Permanently discontinue subsequent infusions.<br>ADA negative pre and post infusion |

| | | | | | | | |
|---|---|---|---|---|---|---|---|
| | | | was completed | tachycardia, nausea and chills<br>Moderate fever and malaise/fatigue<br>Severe chills with rigors. | | | |
| **Participant 128-27**<br>30 mg/kg IV x3 | IRR | D0 (W0) | Within 3 hours | Mild chills, malaise/fatigue, arthralgia, myalgia.<br>Moderate fever | Within 24 hours | None | Acceptable to re-infuse the participant with slow infusion rate (60 minutes) and extend observation period. . Participant received infusion at D224 (W32) and didn’t report any Unsolicited AEs, IRRs or mAb reactions<br><br>ADA negative pre and post infusion |
| **Participant 128-21**<br>30 mg/kg IV x3 | mAb reaction | D0 (W0) | 60 minutes after completion of infusion | Mild facial flushing | 1-2 min | None | Acceptable to re-infuse the participant with slow infusion rate (60 minutes) and extend observation period.<br>Participant didn’t receive infusion at D112 (W16) (missed visit)<br><br>Participant received infusion on D224 (W32). No solicited AEs, IRRs, or mAbs were reported.<br><br>ADA negative pre and post infusion |
| **Participant 128-35**<br>30 mg/kg IV x3 | mAb reaction | D0 (W0) | 24 hours after SPA | Moderate generalized pruritus | Within 72 hours | None | Acceptable to re-infuse the participant with slow infusion rate (60 minutes) and extend observation period. Participant received infusions at D112 (W16) and D224 (W32) and didn’t report any Unsolicited AEs, IRRs or mAb reactions<br><br>ADA negative pre and post infusion |

*Times are approximate; ranges reflect duration of different symptoms.

** ADA results were available after the study participants had completed the study follow-up; ADA post infusion was assessed 16 weeks after infusions 2 and 3.

Table S2. Body weight and IgG normalized VRC07523LS Levels in $ng^{-15}$ (pg mAb/ng IgG per kg), by Specimen Type, Treatment Arm, Sex at Birth, and Visit.

| Specimen type | Sex | Treatment | Visit | n | Median | IQR |
| --- | --- | --- | --- | --- | --- | --- |
| Cervicovaginal secretions | F | 10 mg/kg | Baseline | 4 | 0.00011 | 0.000098-0.00037 |
| | | | 2 weeks post $1^{st}$ infusion | 5 | 0.059 | 0.038-0.13 |
| | | | 2 weeks post $3^{rd}$ infusion | 5 | 0.12 | 0.06-0.13 |
| | | | 16 weeks post $3^{rd}$ infusion | 2 | 0.012 | 0.0077-0.016 |
| | | 30 mg/kg | Baseline | 5 | 0.00014 | 0.000032-0.001 |
| | | | 2 weeks post $1^{st}$ infusion | 5 | 0.23 | 0.2-0.28 |
| | | | 2 weeks post $3^{rd}$ infusion | 6 | 0.24 | 0.21-0.31 |
| | | | 16 weeks post $3^{rd}$ infusion | 3 | 0.026 | 0.017-0.036 |
| Rectal secretions | F | 10 mg/kg | Baseline | 5 | 0.015 | 0.014-0.024 |
| | | | 2 weeks post $1^{st}$ infusion | 6 | 0.015 | 0.01-0.021 |
| | | | 2 weeks post $3^{rd}$ infusion | 5 | 0.035 | 0.033-0.052 |
| | | | 16 weeks post $3^{rd}$ infusion | 6 | 0.033 | 0.014-0.039 |
| | M | | Baseline | 4 | 0.022 | 0.018-0.03 |
| | | | 2 weeks post $1^{st}$ infusion | 4 | 0.059 | 0.039-0.061 |
| | | | 2 weeks post $3^{rd}$ infusion | 3 | 0.0055 | 0.0055-0.0055 |
| | | | 16 weeks post $3^{rd}$ infusion | 4 | 0.022 | 0.02-0.023 |
| | F | 30 mg/kg | Baseline | 4 | 0.061 | 0.017-0.14 |
| | | | 2 weeks post $1^{st}$ infusion | 6 | 0.1 | 0.04-0.17 |
| | | | 2 weeks post $3^{rd}$ infusion | 6 | 0.033 | 0.022-0.066 |
| | | | 16 weeks post $3^{rd}$ infusion | 4 | 0.024 | 0.018-0.055 |
| | M | | Baseline | 6 | 0.0074 | 0.0042-0.0084 |
| | | | 2 weeks post $1^{st}$ infusion | 7 | 0.0087 | 0.0079-0.014 |
| | | | 2 weeks post $3^{rd}$ infusion | 4 | 0.024 | 0.017-0.031 |
| | | | 16 weeks post $3^{rd}$ infusion | 6 | 0.024 | 0.0085-0.039 |

| | | | | | | |
|---|---|---|---|---|---|---|
| Semen | M | 10 mg/kg | Baseline | 5 | 0.00023 | 0.00018-0.00025 |
| | | | 2 weeks post $1^{st}$ infusion | 5 | 0.083 | 0.056-0.11 |
| | | | 2 weeks post $3^{rd}$ infusion | 3 | 0.13 | 0.11-0.16 |
| | | | 16 weeks post $3^{rd}$ infusion | 4 | 0.027 | 0.024-0.031 |
| | | 30 mg/kg | Baseline | 7 | 0.00036 | 0.00028-0.00047 |
| | | | 2 weeks post $1^{st}$ infusion | 7 | 0.26 | 0.17-0.37 |
| | | | 2 weeks post $3^{rd}$ infusion | 5 | 0.26 | 0.24-0.42 |
| | | | 16 weeks post $3^{rd}$ infusion | 6 | 0.029 | 0.019-0.078 |
| Sera | F | 10 mg/kg | Baseline | 6 | 0.000029 | 0.000026-0.000034 |
| | | | 2 weeks post $1^{st}$ infusion | 6 | 0.13 | 0.12-0.15 |
| | | | 2 weeks post $3^{rd}$ infusion | 6 | 0.18 | 0.15-0.18 |
| | | | 16 weeks post $3^{rd}$ infusion | 6 | 0.026 | 0.022-0.033 |
| | M | | Baseline | 5 | 0.000021 | 0.000021-0.000027 |
| | | | 2 weeks post $1^{st}$ infusion | 5 | 0.087 | 0.076-0.096 |
| | | | 2 weeks post $3^{rd}$ infusion | 3 | 0.1 | 0.1-0.13 |
| | | | 16 weeks post $3^{rd}$ infusion | 4 | 0.021 | 0.019-0.025 |
| | F | 30 mg/kg | Baseline | 6 | 0.000033 | 0.000028-0.000037 |
| | | | 2 weeks post $1^{st}$ infusion | 6 | 0.27 | 0.25-0.3 |
| | | | 2 weeks post $3^{rd}$ infusion | 6 | 0.36 | 0.3-0.46 |
| | | | 16 weeks post $3^{rd}$ infusion | 4 | 0.054 | 0.048-0.066 |
| | M | | Baseline | 7 | 0.000024 | 0.000019-0.000024 |
| | | | 2 weeks post $1^{st}$ infusion | 7 | 0.22 | 0.22-0.28 |
| | | | 2 weeks post $3^{rd}$ infusion | 5 | 0.3 | 0.28-0.33 |
| | | | 16 weeks post $3^{rd}$ infusion | 6 | 0.04 | 0.016-0.058 |
| | F | 10 mg/kg | Baseline | 6 | 0.00098 | 0.00052-0.0016 |

| | | | | | | |
|---|---|---|---|---|---|---|
| Cervical biopsy lysates | | | 2 weeks post $1^{st}$ infusion | 6 | 0.062 | 0.039-0.078 |
| | | | 2 weeks post $3^{rd}$ infusion | 6 | 0.077 | 0.06-0.089 |
| | | | 16 weeks post $3^{rd}$ infusion | 5 | 0.0081 | 0.0077-0.021 |
| | | 30 mg/kg | Baseline | 6 | 0.00068 | 0.0003-0.0014 |
| | | | 2 weeks post $1^{st}$ infusion | 4 | 0.13 | 0.12-0.15 |
| | | | 2 weeks post $3^{rd}$ infusion | 5 | 0.15 | 0.14-0.21 |
| | | | 16 weeks post $3^{rd}$ infusion | 4 | 0.03 | 0.021-0.034 |
| Rectal biopsy lysates | F | 10 mg/kg | Baseline | 6 | 0.0011 | 0.001-0.0018 |
| | | | 2 weeks post $1^{st}$ infusion | 6 | 0.14 | 0.13-0.16 |
| | | | 2 weeks post $3^{rd}$ infusion | 6 | 0.18 | 0.15-0.19 |
| | | | 16 weeks post $3^{rd}$ infusion | 6 | 0.013 | 0.0024-0.03 |
| | M | | Baseline | 5 | 0.0006 | 0.00043-0.00069 |
| | | | 2 weeks post $1^{st}$ infusion | 5 | 0.087 | 0.078-0.093 |
| | | | 2 weeks post $3^{rd}$ infusion | 3 | 0.15 | 0.14-0.16 |
| | | | 16 weeks post $3^{rd}$ infusion | 4 | 0.023 | 0.017-0.024 |
| | F | 30 mg/kg | Baseline | 6 | 0.0013 | 0.0011-0.0015 |
| | | | 2 weeks post $1^{st}$ infusion | 6 | 0.57 | 0.53-0.6 |
| | | | 2 weeks post $3^{rd}$ infusion | 5 | 0.59 | 0.53-0.63 |
| | | | 16 weeks post $3^{rd}$ infusion | 4 | 0.083 | 0.07-0.097 |
| | M | | Baseline | 6 | 0.00086 | 0.00066-0.00089 |
| | | | 2 weeks post $1^{st}$ infusion | 7 | 0.29 | 0.19-0.33 |
| | | | 2 weeks post $3^{rd}$ infusion | 5 | 0.43 | 0.42-0.5 |
| | | | 16 weeks post $3^{rd}$ infusion | 6 | 0.044 | 0.016-0.089 |
| Vaginal biopsy lysates | F | 10 mg/kg | Baseline | 6 | 0.001 | 0.00075-0.0013 |
| | | | 2 weeks post $1^{st}$ infusion | 6 | 0.077 | 0.07-0.079 |
| | | | 2 weeks post $3^{rd}$ infusion | 6 | 0.11 | 0.083-0.11 |

| | | | | | | |
|---|---|---|---|---|---|---|
| | | | 16 weeks post $3^{rd}$ infusion | 5 | 0.015 | 0.0043-0.023 |
| | | 30 mg/kg | Baseline | 6 | 0.0038 | 0.00098-0.0069 |
| | | | 2 weeks post $1^{st}$ infusion | 4 | 0.19 | 0.15-0.22 |
| | | | 2 weeks post $3^{rd}$ infusion | 5 | 0.15 | 0.013-0.22 |
| | | | 16 weeks post $3^{rd}$ infusion | 4 | 0.043 | 0.038-0.077 |

#### Table S3. Protein normalized VRC07523LS Levels in $mg^{-9}$ (pg mAb/mg protein per kg), by Specimen Type, Treatment Arm, Sex at Birth, and Visit.

| Specimen type | Sex | Treatment | Visit | n | Median | IQR |
| --- | --- | --- | --- | --- | --- | --- |
| Cervicovaginal secretions | F | 10 mg/kg | 2 weeks post $1^{st}$ infusion | 5 | 2.9 | 0.65, 6.5 |
| | | | 2 weeks post $3^{rd}$ infusion | 5 | 2.4 | 2.3, 2.7 |
| | | | 16 weeks post $3^{rd}$ infusion | 2 | 0.29 | 0.2, 0.38 |
| | | 30 mg/kg | 2 weeks post $1^{st}$ infusion | 5 | 6.0 | 3.1, 21 |
| | | | 2 weeks post $3^{rd}$ infusion | 6 | 4.6 | 3.7, 17 |
| | | | 16 weeks post $3^{rd}$ infusion | 3 | 0.2 | 0.12, 0.44 |
| Rectal secretions | F | 10 mg/kg | 2 weeks post $1^{st}$ infusion | 6 | 0.029 | 0.024, 0.045 |
| | | | 2 weeks post $3^{rd}$ infusion | 6 | 0.049 | 0.041, 0.053 |
| | | | 16 weeks post $3^{rd}$ infusion | 6 | 0.038 | 0.031, 0.046 |
| | M | | 2 weeks post $1^{st}$ infusion | 4 | 0.035 | 0.03, 0.038 |
| | | | 2 weeks post $3^{rd}$ infusion | 3 | 0.037 | 0.028, 0.043 |
| | | | 16 weeks post $3^{rd}$ infusion | 4 | 0.031 | 0.029, 0.035 |
| | F | 30 mg/kg | 2 weeks post $1^{st}$ infusion | 6 | 0.053 | 0.042, 0.057 |
| | | | 2 weeks post $3^{rd}$ infusion | 6 | 0.037 | 0.034, 0.04 |
| | | | 16 weeks post $3^{rd}$ infusion | 4 | 0.042 | 0.035, 0.048 |
| | M | | 2 weeks post $1^{st}$ infusion | 7 | 0.033 | 0.029, 0.035 |
| | | | 2 weeks post $3^{rd}$ infusion | 4 | 0.04 | 0.038, 0.049 |
| | | | 16 weeks post $3^{rd}$ infusion | 6 | 0.038 | 0.028, 0.041 |
| Semen | M | 10 mg/kg | 2 weeks post $1^{st}$ infusion | 5 | 0.2 | 0.13, 0.21 |
| | | | 2 weeks post $3^{rd}$ infusion | 3 | 0.19 | 0.17, 0.2 |
| | | | 16 weeks post $3^{rd}$ infusion | 4 | 0.05 | 0.047, 0.052 |

| | | | | | | |
|---|---|---|---|---|---|---|
| | | 30 mg/kg | 2 weeks post $1^{st}$ infusion | 7 | 0.52 | 0.3, 0.65 |
| | | | 2 weeks post $3^{rd}$ infusion | 5 | 0.68 | 0.33, 0.7 |
| | | | 16 weeks post $3^{rd}$ infusion | 6 | 0.089 | 0.052, 0.18 |
| Sera | F | 10 mg/kg | 2 weeks post $1^{st}$ infusion | 6 | 15 | 13, 18 |
| | | | 2 weeks post $3^{rd}$ infusion | 6 | 20 | 18, 21 |
| | | | 16 weeks post $3^{rd}$ infusion | 6 | 3.0 | 2.6, 39 |
| | M | | 2 weeks post $1^{st}$ infusion | 5 | 11 | 8.8, 12 |
| | | | 2 weeks post $3^{rd}$ infusion | 3 | 13 | 13, 16 |
| | | | 16 weeks post $3^{rd}$ infusion | 4 | 2.5 | 2.2, 2.9 |
| | F | 30 mg/kg | 2 weeks post $1^{st}$ infusion | 6 | 35 | 32, 38 |
| | | | 2 weeks post $3^{rd}$ infusion | 6 | 45 | 38, 54 |
| | | | 16 weeks post $3^{rd}$ infusion | 4 | 7.0 | 6.0, 9.0 |
| | M | | 2 weeks post $1^{st}$ infusion | 7 | 26 | 25, 33 |
| | | | 2 weeks post $3^{rd}$ infusion | 5 | 33 | 31, 43 |
| | | | 16 weeks post $3^{rd}$ infusion | 6 | 4.0 | 1.8, 5.8 |
| Cervical biopsy lysates | F | 10 mg/kg | 2 weeks post $1^{st}$ infusion | 6 | 1.6 | 1.5, 2.9 |
| | | | 2 weeks post $3^{rd}$ infusion | 6 | 2.6 | 1.8, 4.0 |
| | | | 16 weeks post $3^{rd}$ infusion | 5 | 0.52 | 0.07, 0.99 |
| | | 30 mg/kg | 2 weeks post $1^{st}$ infusion | 4 | 5.5 | 4.0, 7.9 |
| | | | 2 weeks post $3^{rd}$ infusion | 5 | 6.6 | 4.0, 6.7 |
| | | | 16 weeks post $3^{rd}$ infusion | 4 | 1.2 | 0.71, 1.6 |
| Rectal biopsy lysates | F | 10 mg/kg | 2 weeks post $1^{st}$ infusion | 6 | 2.1 | 1.9, 2.4 |
| | | | 2 weeks post $3^{rd}$ infusion | 6 | 2.3 | 2.3, 2.8 |

| | | | | | | |
|---|---|---|---|---|---|---|
| | | | 16 weeks post $3^{rd}$ infusion | 6 | 0.2 | 0.033, 0.43 |
| | M | | 2 weeks post $1^{st}$ infusion | 5 | 1.5 | 1.1, 1.6 |
| | | | 2 weeks post $3^{rd}$ infusion | 3 | 2.1 | 1.7, 2.2 |
| | | | 16 weeks post $3^{rd}$ infusion | 4 | 0.26 | 0.17. 0.33 |
| | F | 30 mg/kg | 2 weeks post $1^{st}$ infusion | 6 | 7.7 | 6.6, 8.7 |
| | | | 2 weeks post $3^{rd}$ infusion | 5 | 9.5 | 6.1, 9.9 |
| | | | 16 weeks post $3^{rd}$ infusion | 4 | 1.2 | 0.97, 1.4 |
| | M | | 2 weeks post $1^{st}$ infusion | 7 | 2.5 | 2.0, 5.3 |
| | | | 2 weeks post $3^{rd}$ infusion | 5 | 7.2 | 5.2, 7.5 |
| | | | 16 weeks post $3^{rd}$ infusion | 6 | 0.55 | 0.32, 0.84 |
| Vaginal biopsy lysates | F | 10 mg/kg | 2 weeks post $1^{st}$ infusion | 6 | 2.2 | 1.6, 3.0 |
| | | | 2 weeks post $3^{rd}$ infusion | 6 | 2.7 | 1.7, 4.2 |
| | | | 16 weeks post $3^{rd}$ infusion | 5 | 0.66 | 0.046, 0.7 |
| | | 30 mg/kg | 2 weeks post $1^{st}$ infusion | 4 | 5.3 | 3.9, 6.4 |
| | | | 2 weeks post $3^{rd}$ infusion | 5 | 3.8 | 0.058, 4.9 |
| | | | 16 weeks post $3^{rd}$ infusion | 4 | 0.51 | 0.087, 0.96 |

### Table S4. AE grading exceptions.

| |
| --- |
| Unintentional Weight Loss was required to be reported as an AE only if it was considered to be potentially deleterious to the participant’s health |
| Infusion Site Erythema or Redness and Infusion Site Induration or Swelling did not consider surface area and interference with usual social and functional activities such that:<br>▪ Grade 1 (mild) is: 2.5 to < 5 cm in diameter;<br>▪ Grade 2 (moderate) is: ≥ 5 to < 10 cm in diameter;<br>▪ Grade 3 (severe) is: ≥ 10 cm in diameter OR Ulceration OR Secondary infection OR Phlebitis OR Sterile abscess OR Drainage;<br>▪ Grade 4 is: Potentially life-threatening consequences (e.g., abscess, exfoliative dermatitis, necrosis involving dermis or deeper tissue) |
| Creatinine was required to be reported as an AE only if it was gradable per the increase from local lab ULN/reference range parameter. Elevated creatinine was not graded based on the change from the baseline parameter. |
| Creatinine clearance or eGFR is required to be reported based only on the reported value or if dialysis was needed. Creatinine clearance or eGFR was not graded based on the change from the baseline parameter. |
| Ab reactions not represented in the DAIDS Table were graded per the “infusion related reaction” row from the Common Terminology Criteria for Adverse Events (CTCAE) from the US DHHS (Version 5.0. Published November 27, 2017, available at (1).) |

### Supplemental Figures

#### Figure S1. No significant correlations among rectal biopsy VRC07-523LS Levels in females and their levels in the female genital tract.

Dose normalized rectal biopsy VRC07-523LS Levels in infused participants receiving 10mg/Kg x3 (blue) or 30mg/Kg X3 (red) were correlated with those in cervical biopsies (left column), vaginal biopsies (center column) and cervicovaginal secretions (right column). VRC07-523LS concentrations were normalized to total IgG in each compartment (using Bioplex measurements for mucosal samples) and divided by the total mAb amount (mg x Kg). Spearman correlations were examined at 2 weeks post 1rst infusion (top row), 2 weeks post $3^{rd}$ infusion (middle row) and 16 weeks post $3^{rd}$ infusion (bottom row) and depicted with r and p value. Black line indicates a linear regression fitted with the datapoints, and the gray area represents the 95% confidence interval of the fitted line.

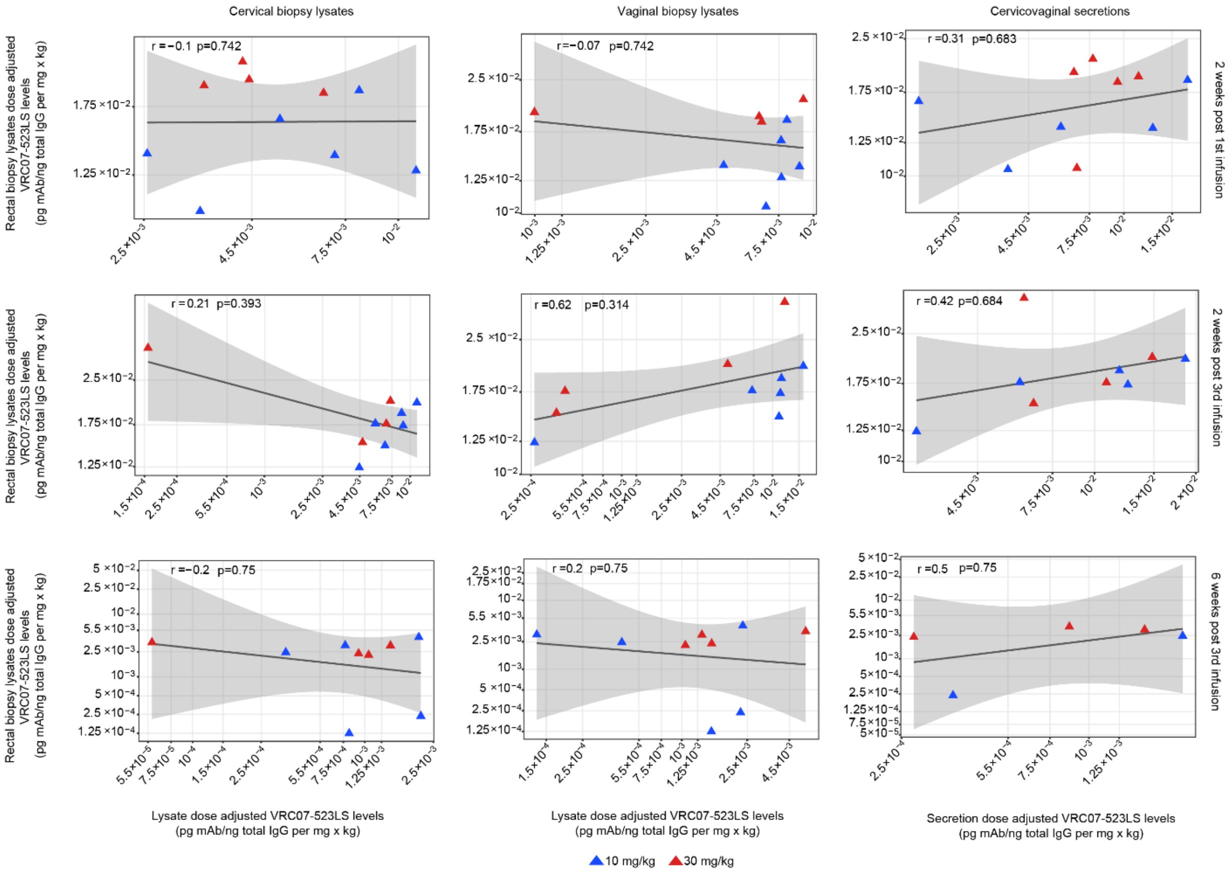

#### Figure S2. VRC07-523LS Levels in the female genital tract compartments do not consistently correlate with each other.

Dose normalized VRC07-523LS Levels in infused participants receiving 10mg/Kg x3 (blue) or 30mg/Kg x3 (red) were not correlated in vaginal vs cervical biopsies (left column), vaginal biopsies vs cervicovaginal secretions (center column) and cervical biopsies vs cervicovaginal secretions (right column). VRC07-523LS concentrations were normalized to total IgG in each compartment (using Bioplex measurements for mucosal samples) and divided by the total dose of mAb (mg x Kg). Spearman correlations were examined at 2 weeks post 1rst infusion (top row), 2 weeks post $3^{rd}$ infusion (middle row) and 16 weeks post $3^{rd}$ infusion (bottom row) and depicted by r and p value. Black line indicates a linear regression fitted with the datapoints, and the gray area represents the 95% confidence interval of the fitted line.

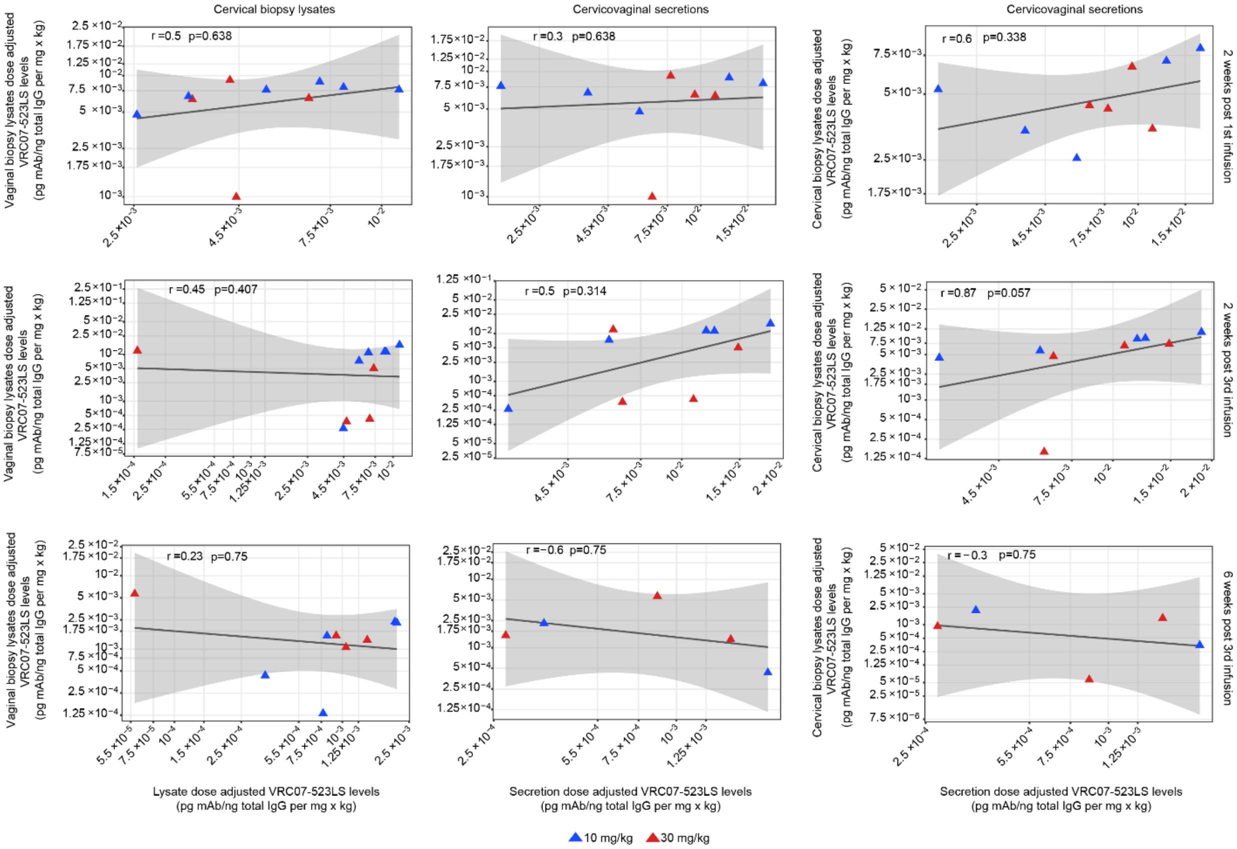

### References

1. Adverse Event Reporting Guidelines or Common Terminology Criteria for Adverse Events (CTCAE) (Adverse Event Reporting Guidelines or Common Terminology Criteria for Adverse Events (CTCAE). https://dctd.cancer.gov/research/ctep-trials/for-sites/adverse-events/ctcae-v5-5x7.pdf
